# Which hubs pay the cost? Dimensions of hubness and ionic homeostasis signature in focal epilepsies

**DOI:** 10.64898/2026.12.11.26370239

**Authors:** Lucas Gauer, Roy AM Haast, Mikhael Azilinon, Mohamed Mounir El Mendili, Julia Makhalova, Hugo Dary, Vera Dinkelacker, Wafaa Zaaraoui, Fabrice Bartolomei, Jean-Philippe Ranjeva, Maxime Guye

## Abstract

Brain hubs are conceptually defined as highly central and connected regions, associated with high metabolic demands and could be more susceptible to energetic stress. On the other hand, high connectivity of within-hub networks could provide protective redundancy. These concepts need clarification when studying drug-resistant focal epilepsies, which are prototypical network diseases with surgical implications. Yet, there is no consensus definition of “hubness”, and hubs represent different objects when considering structural, functional connectivity or different graph metrics. Whether this diversity of mathematical and methodological definitions reflects an underlying physiology with clinical implications is unknown.

We conducted a multimodal 7 T MRI study with 59 healthy controls and 104 patients comparable for age and sex with drug-resistant focal epilepsy. We acquired diffusion-weighted and resting-state functional MRI connectomes, sodium signal parameters (total sodium concentration, TSC; and short T_2_* signal fraction, *f*_Na_), and epileptogenicity maps defined by stereo-EEG for 39 patients. In controls, twenty centrality metrics of both functional and structural connectivity were correlated and clustered into empirical hubness dimensions, which were related to normative physiological maps and sodium metrics, against spatial autocorrelation-preserving nulls. In patients, we assessed whether each dimension was associated with a reorganisation of hubness level, topology or topography, ionic homeostasis, or clinical outcomes.

We observed that centrality metrics empirically collapse into three spatially distinct hubness dimensions: a functional connectivity core (FC core), a structural connectivity core (SC core) and structural connectivity bridges (SC bridges). FC core hubness followed the unimodal-heteromodal gradient (*ρ* = 0.81) and glucose metabolism mediated a weak coupling with *f*_Na_, while structural hubs split into SC core and SC bridges dimensions with distinct total sodium concentrations (*ρ* = −0.14 and +0.17, respectively). Patients showed global alterations in sodium parameters (TSC: *d* = +0.62, *P* = .010; *f*_Na_: *d* = −0.71, *P* = .003) and FC core hubness (*d* = −1.60, *P_BH_* < .001) which concentrated more on middle-range regions than hubs themselves, and the reorganisation of structural bridges was a candidate signal of poor surgical outcome (*d* = −0.72, *P* = .006).

We conclude that hubness can be described as three dimensions, each with a distinct physiological basis. Contrary to the hub vulnerability hypothesis, in drug-resistant focal epilepsies the network is reorganised at the periphery rather than at its hubs.

## Introduction

The application of graph theory to structural and functional brain networks has identified highly connected or central “hub” regions.^1–3^ Hubs are important for understanding brain network organisation and structure–function relationships,^4^ as well as pathological states, both mechanistically through the hub vulnerability hypothesis^5^ or through the cognitive consequences of a focal disease.^6^

The existence of hubs is associated with the “wiring cost hypothesis”, according to which these regions are metabolically expensive to maintain, owing to their dense, long-range axonal connections and high functional activity.^7–12^ This concept underpins the “hub vulnerability hypothesis”: regions with high metabolic demands are particularly susceptible to energetic stress associated with pathological processes.^13,14^ Consistent with this hypothesis, centrally connected and/or metabolically active regions have been shown to correlate with grey matter atrophy across a wide range of brain diseases, including focal epilepsies.^5,15,16^

Focal epilepsies are a heterogeneous group of disorders altering brain network organisation. Although seizures may present with focal neuro(radio)logical signs, they arise within diverse, distributed networks that contribute to both epileptogenicity and interictal cognitive impairment.^17^ Seizures can, in turn, reshape the global network architecture.^18,19^ Within this framework, the densely interconnected hubs (known also as the “rich-club”) could instead provide a robust backbone of structural connections less prone to such alterations, whereas more peripheral regions or less redundant connections could be disorganised first.^20,21^ Whether hubs are vulnerable or resilient in focal epilepsies is therefore relevant to their potential as therapeutic targets.^22^

The apparent contradictions between vulnerability and redundancy of hubs may arise, at least in part, from the lack of consensus on how hubs are defined. The mathematical graph theory definitions of centrality used to study real-life networks (the Internet, social or transportation networks, etc.) have been applied to brain networks since the first connectomes were described.^23,24,1^ However, while a graph metric can be computed from an adjacency matrix, its topological and biological interpretation depends on whether that matrix encodes tractography-based weights or blood oxygen level-dependent (BOLD) signal correlations.^25^ First, these modalities measure different biological phenomena and only partially overlap. Second, connection-based graphs do not follow the same mathematical behaviour as correlation-based graphs, further complicating the definition and comparability of hubs in empirical brain networks.^26^ In the neuroscience literature, “hubness” is most often defined by ranking regions of interest by degree/strength, betweenness centrality, clustering coefficient, average path length, participation coefficient or a composite score of these metrics.^2,4,27,28^

Hubs also have a distinctive physiological profile: their functional connectivity strength is associated with regional cerebral blood flow and glucose metabolism, making them sites of high energy demand.^29,30^ Using the van den Heuvel hubness score on tractography-based connectomes, we previously identified differences in sodium homeostasis between hub and non-hub regions in healthy subjects and patients with drug-resistant focal epilepsy (DRFE) using 7 T sodium MRI (^23^Na MRI).^27,31^ Indeed, most of the brain’s energy is consumed by the Na^+^/K^+^-ATPase at the level of synaptic transmission, making sodium homeostasis a potential proxy for the metabolic state of tissues.^7,32,33^ By quantifying total sodium concentration (TSC, mM) and the short *T*_2_^∗^ signal fraction from the multi-echo decay (*f*_Na_, non-dimensional), ^23^Na MRI can probe sodium ion environment and flux, being sensitive not only to structural changes but also functional alteration such as energetic stress. However, the cellular determinants of ^23^Na MRI signal in living tissues remain incompletely characterised.^34–36^ Our previous studies relied on a single composite hubness score derived from structural connectomes, leaving unclear whether the observed sodium differences depended on this particular definition, and how the two sodium measures relate to physiological parameters.

In this study, we take an empirical approach to hub definition. Rather than committing to a single graph theory-based metric or definition, we use the diversity of centrality measures across structural (SC) and resting-state functional (FC) connectomes to describe distinct dimensions of hubness in healthy controls. We then test whether these dimensions have distinct physiological substrates by relating them to normative maps of synaptic density, energy metabolism, perfusion, myelin, and functional hierarchy, and whether each carries a distinctive sodium signature. Relating hubness and sodium measures to the same normative maps allows us to ask whether the sodium signature of hubs reflects their energy demand, as predicted by the hub vulnerability hypothesis, or another tissue property. Finally, we test whether DRFE preferentially disrupts a specific hub dimension and if this is associated with a distinctive ionic profile, epileptogenicity or surgical outcome.

## Materials and methods

### Participants

We included 59 healthy controls and 104 patients with DRFE undergoing presurgical evaluation at La Timone University Hospital in Marseille. For 39 patients, this evaluation included a stereotactic-EEG (SEEG) as part of the clinical care. Patients and controls did not differ in age (32.5 ± 11.0 *vs.* 31.3 ± 11.3 years, *P* = .27) or sex (54 % *vs.* 42 % male, *P* = .19). Data were collected within two prospective studies (EPINOV trial, NCT03643016; and NEURO7T, 2016-A01785-46). All participants provided informed consent in compliance with the Declaration of Helsinki, and the protocols were approved by the local ethics committee (Comité de Protection des Personnes sud Méditerranée 1) and complied with the requirements of the national personal data regulation committee (Commission Nationale de l’Informatique et des Libertés).

All participants were scanned on one of two successive whole-body 7 T MRI systems (Magnetom Step 2, then Terra; Siemens Healthineers; scanner distribution in the Supplementary Methods). Participants with anatomical lesions large enough to compromise automated segmentation were excluded, and each processing step underwent visual quality control. After quality control, rs-fMRI data were available for 42 controls and 54 patients, DWI connectomes for 32 controls and 43 patients, sodium MRI for 42 controls and 50 patients, and SEEG-defined epileptogenicity for 39 patients; 30 controls (29 with sodium data) and 22 patients (16 with sodium data) had both connectome types. The modality-by-participant matrix is detailed in Supplementary Fig. 1. To maximise statistical power, each analysis included every participant with the modalities it required, rather than restricting all analyses to participants with complete datasets; sample sizes are therefore reported for each analysis.

### MRI acquisition

Each participant was scanned in a single session using a 1Tx/32Rx ^1^H head coil (Nova Medical, Wilmington, USA) for anatomical, diffusion and functional imaging and a dual-tuned ^23^Na/^1^H birdcage coil for sodium imaging.^37^ The protocol comprised a 0.6 mm isotropic MP2RAGE for anatomical imaging; diffusion-weighted imaging (DWI) with two opposite phase-encoding directions (80 directions, b = 1000 and 2000 s/mm^2^, 13 b0 volumes interleaved along the different diffusion sensitized acquisitions, 1.12 mm isotropic); two resting-state functional MRI (rs-fMRI) runs with opposite phase-encoding directions (multiband GE-EPI, eyes closed); and multi-echo density-adapted 3D radial ^23^Na imaging (3 mm isotropic, 24 echo times from 0.20 to 70.78 ms), calibrated with six agar reference tubes at 25–100 mM placed in the field of view.^38^ Full acquisition parameters are given in the Supplementary Methods.

### Anatomical processing and parcellation

Segmentation and parcellation were performed with FreeSurfer (v6.0, https://surfer.nmr.mgh.harvard.edu) on the *B*_1_^+^-corrected MP2RAGE UNI images and the Virtual Epileptic Patient (VEP) atlas.^39,40^ The VEP atlas comprises 162 parcels (73 cortical and 8 subcortical per hemisphere) which define the common frame in which all subject-level metrics were extracted (structural and functional connectivity, sodium, epileptogenicity).

### Resting-state fMRI and functional connectomes

Functional data were preprocessed with fMRIPrep v20.2.3, based on Nipype v1.6.1,^41,42^ including susceptibility distortion correction estimated from the opposite phase-encoding references, head-motion and slice-timing correction, boundary-based co-registration to the anatomical reference, resampling to standard space in a single interpolation step, and computation of motion and physiological confound series; the complete workflow description is detailed in the Supplementary Methods.

VEP parcel time series were extracted with nilearn^43^ (*NiftiLabelsMasker*) and denoised (*signal.clean*) following the *simple* strategy: 24 motion parameters, mean white matter and CSF signals, and cosine drift basis were regressed out, without global signal regression (GSR).^44,45^ Frames with framewise displacement (FD) above 0.30 mm were censored, and runs with mean FD above 0.25 mm, more than 80 % censored frames, or less than 60 s of retained data were excluded. Censored frames were replaced by cubic-spline interpolation before a 0.10 Hz low-pass filter was applied, and confound regression was estimated on retained frames only. The two runs were *z*-scored and concatenated.

Static FC was computed with the default nilearn *(connectome.ConnectivityMeasure)* estimator as the Pearson correlation matrix of the denoised parcel time series.^43^ Negative edges were set to zero and graphs were proportionally thresholded across densities of 7.5–20 %; each FC graph metric was summarised as the area under the curve (AUC) across this density range.^28^ Dynamic FC (dFC) used the temporally continuous stream with spatial distance-weighted per-frame connectivity over non-censored frames, interpolated frames being excluded from the frame weights.^46^ Because censoring breaks temporal adjacency, the temporal variability (SD) of the participation coefficient was computed but switching-count metrics (like flexibility, promiscuity) were excluded.^47^

### Diffusion MRI and structural connectomes

DWI images were denoised and corrected for Gibbs artefacts, image bias, susceptibility and eddy-current distortions (MRtrix3, FSL),^48^ and the anatomical images were co-registered to DWI space (ANTs).^49^ Ten million streamlines were generated with anatomically constrained tractography^50^ and filtered with the SIFT2 algorithm.^51^ Weighted connectomes were built using the VEP parcels as nodes and SIFT2-weighted streamline counts between each pair of nodes as edge weights; full parameters are given in the Supplementary Methods.

### Sodium MRI processing

Multi-echo sodium images were denoised, corrected for motion, and fitted voxel-wise with a bi-exponential model to generate TSC and *f*_Na_ maps normalised to the reference tubes.^37,38^ The VEP parcellation was co-registered and resampled into sodium space, voxels with a CSF probability > 0.1 were excluded, and the mean TSC and *f*_Na_ of each parcel were computed (details in the Supplementary Methods).

### SEEG and epileptogenicity definition

SEEG electrode implantation, recording and localisation followed clinical guidelines and the procedures described in our previous study.^52,31^ The epileptogenicity index^53^ (EI) was computed for each bipolar derivation after visual inspection of at least two seizures (J.M., F.B., L.G.), and each explored VEP parcel was labelled epileptogenic zone (EZ, EI ≥ 0.4), propagation zone (PZ, 0.1 < EI < 0.4 with sustained discharge) or non-involved zone (NIZ); the remaining parcels were labelled non-explored.

### Centrality metrics and hubness dimensions

We computed 20 nodal centrality metrics used in the literature to define hubs in structural and functional connectomes: strength and core measures (strength, eigenvector centrality, *s*-core level), path measures (betweenness and harmonic centrality), clustering coefficients, participation coefficients and within-module degree *z*-scores (with modules defined at the subject level, group-level and cross-modal), and temporal variability of participation coefficient. Definitions and interpretations are detailed in Supplementary Table 1 and relied mostly on the *bctpy* toolbox (https://github.com/aestrivex/bctpy), the Python version of the Brain Connectivity Toolbox.^54^

Hubness dimensions were derived in the 30 controls with both connectomes. Each metric was rank-transformed within each subject across the 162 parcels and averaged across subjects into one group map per metric. The 20 × 20 Spearman correlation matrix between these maps was clustered by average linkage on 1 − |*ρ*| (*scipy.cluster.hierarchy*),^55^ and the number of metric clusters was chosen by bootstrap stability under participant resampling (details in the Supplementary Methods).^56,57^ For each metric cluster, a principal component analysis of the *z-*scored member metrics group maps (oriented so that higher values indicate higher hubness) was performed once in controls, and the loadings of the first principal component were kept as fixed weights (Supplementary Table 2). A composite hubness map was then computed for every participant, controls and patients alike, as the loading-weighted sum of the participant’s own member metric maps (each scaled by its standard deviation in controls, or rank-transformed within subject for rank-based analyses). Therefore, each cluster defines one hubness dimension, characterised by the correlation of each member metric with the composite. Whole-map similarity between dimensions was quantified by Spearman correlation; and the overlap of their hub sets was quantified by the Dice coefficient after binarising each map at its top-ranked parcels, for thresholds of 5–30 % of parcels in 2.5 % steps; and both were tested against variogram-null surrogate maps (see Statistical analysis).

The patients’ hubness maps obtained were then compared with the normative controls maps by three parameters, for each hubness dimension. First, hubness level: the participant’s mean composite value across parcels. Second, the hubness topography: the Spearman correlation between the rank of the subject’s parcels and the mean rank of controls’ parcels (with leave-one-out method when the subject is a control participant). Third, the hubness-dependent disruption: following Achard et al.,^58^ each parcel’s deviation from the normative map was plotted against its normative hubness (a deviation concentrated at the hub end indicating preferential hub targeting). Deviation profiles were fitted per participant with cubic splines and averaged per group, to identify the range of hubness level over which the difference between patients and controls was statistically significant (excluding the null bootstrap 95 % confidence interval).

### Normative physiological maps and correlates with hubness and sodium metrics

Reference physiological maps were obtained using the *neuromaps* toolbox and parcellated into the VEP atlas.^59^ Maps were selected a priori to test the main candidate determinants of the hub vulnerability hypothesis and of the sodium signal (energy metabolism, perfusion, synaptic activity and myelin content), together with functional gradients to locate hub dimensions on functional hierarchy. To limit the number of tests, we retained one map per parameter, acquired in healthy adults of an age range comparable to our cohort, and derived from the largest sample when several were available. We included maps of cerebral metabolic rates of glucose (CMRglc)^12^ and oxygen (CMRO_2_)^9^ and a derived aerobic glycolysis index (CMRglc/CMRO_2_, which increases with non-oxidative glucose use);^60^ cerebral blood flow (CBF)^9^ and volume (CBV);^9^ synaptic density (synaptic vesicle glycoprotein 2A, SV2A),^61^ T1w/T2w myelin ratio,^62^ and the three principal functional gradients.^63^

The group-mean hubness dimensions maps and the group-mean sodium maps of controls were correlated (Spearman) with each normal physiology map. Subject-level coupling between each hubness dimension and each sodium measure was estimated as the partial Spearman correlation across parcels, controlling for CSF fraction and parcel volume, and was summarised as the median across participants with bootstrap confidence intervals. Finally, we tested whether each sodium-hubness dimension coupling was specific to the sodium signal or explained by another physiological parameter: the analysis was repeated after additionally controlling for the normative map most strongly correlated (absolute Spearman *ρ*) with that sodium measure. A coupling abolished by this adjustment would be accounted for by the spatial distribution of the correlate. Conversely, a coupling that persisted would indicate that the sodium measure carries information not explained by this correlate (although other unmeasured parameters could still contribute).

### Hubness and epileptogenicity

In SEEG-explored patients, the hubness of each explored parcel was expressed as its within-participant percentile, and the mean percentile of EZ, PZ and NIZ parcels was compared with paired zone differences (bootstrap). The dependence of the epileptogenicity label on hubness was estimated by logistic regression of each label on the hubness percentile with participants treated as clusters (cluster-robust standard errors), yielding an odds ratio (OR) per 10 percentile points, together with the smallest OR detectable at 80 % power with the current data.

### Sodium-hubness coupling in patients

Group differences in TSC and *f*_Na_ were tested at the whole-brain level and per parcel. Per-parcel differences were expressed as robust median *z*-scores of each patient’s parcels relative to the homologous parcels of controls and summarised within SEEG zones.^31^ Sodium-hubness coupling (partial Spearman correlation as above) was compared between groups. To locate sodium changes with respect to network reorganisation, each patient’s parcels were ranked by their role shift on a hubness dimension (patient rank compared to normative rank) and divided into quintiles, and the mean sodium deviation (*z*-score vs. controls) was examined across quintiles and tested by its linear trend.

### Hubness reorganisation and clinical outcomes

Patient deviations from controls on the three hubness reorganisation metrics (global level, topography, and hubness-dependent disruption) were expressed in control standard deviation units (Cohen’s *d* with bias-corrected and accelerated bootstrap 95 % confidence intervals) within clinical strata: epileptic network type (temporal vs. extratemporal), lateralisation of the EZ, MRI-lesional status and surgical outcome (Engel class I vs. II–IV).

### Statistical analysis

All inference was non-parametric and subject-level wherever the data allow. Group contrasts used linear models adjusted for age, sex and scanner (plus mean framewise displacement for FC- and dFC-based measures; and CSF-excluded fraction and parcel volume for sodium measures), and 95 % confidence intervals (CIs) were estimated using bias-corrected and accelerated (BCa) bootstrap (10 000 resamples). Effect sizes are reported as Cohen’s *d*.

Spatial associations between maps were assessed with Spearman correlations. Because parcel maps are spatially autocorrelated, the statistical significance of every spatial statistic was assessed using variogram-matched surrogate maps computed with the BrainSMASH toolbox^64^ (10 000 surrogates for group-level tests, 1000 per subject-level tests).

Benjamini–Hochberg (BH) false discovery rate correction was applied within each hubness dimension, with statistical significance defined as *P*_BH_ < .05. For negative results we report, alongside the corrected *P*-value, either the 95^th^ percentile of the corresponding null (the smallest association the design could not exclude) or the minimum detectable effect (MDE) at 80 % power.

### Graphical summary

A graphical summary of the methods used is presented in Supplementary Fig. 2.

## Results

### Centrality metrics collapse into three hubness dimensions with distinct anatomical correlates

In 30 controls with complete DWI and rs-fMRI connectome data, the 20 centrality metrics showed high collinearity (Figure 1A). Subsequent hierarchical clustering identified three metric families as the smallest partition stable under subject resampling (bootstrap co-assignment of 1.00 within families and 0.00 between, and a four-family partition produced a singleton). The partition was indifferent to the scanner (similarity matrices recomputed per scanner group, *r* = .99, not different from random participant splits of equal size, *P* = .67) and to the denoising strategy (with GSR the same structure re-emerged, with an additional singleton for the FC clustering coefficient; Supplementary Fig. 4).

**Figure 1.**
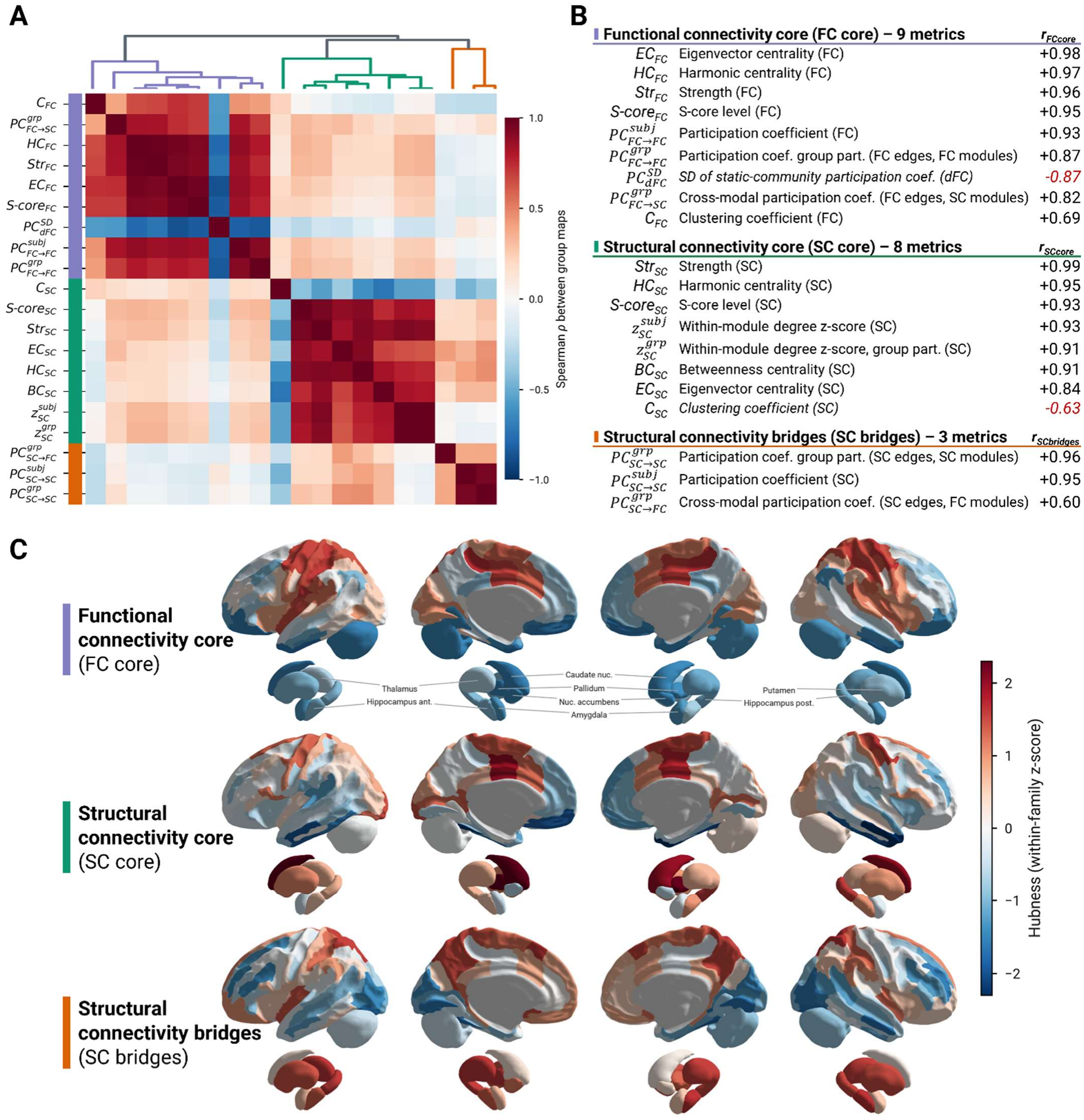
From graph metrics to hub dimensions. **(A)** Spearman correlations between the group-average rank maps of 20 centrality metrics in controls (*n* = 30), ordered by hierarchical clustering (dendrogram); the three-family partition achieved highest bootstrap stability. **(B)** Metric contents of the three hubness dimensions: correlation (*r*) of each member metric with its family composite; negative values (*red*) mark metrics that decrease with increasing hubness. **(C)** Group-mean maps of the three hubness dimensions (within-family *z*-scores).

The primary split followed imaging modality (functional vs. structural connectivity). All FC metrics formed a single family, regardless of the graph-theoretical concept they implement (all |*ρ*| ≥ .69 with the family axis). Clustering coefficients behaved oppositely in the two modalities, increasing with FC core hubness (C_FC_, *r* = +.69) but decreasing with SC core hubness (C_SC_, *r* = −.63). In contrast, SC metrics split into two families: one gathering wiring core metrics including strength, core, path and within-module measures, the other gathering the participation coefficients that can be related to structural “bridging” (Figure 1B).

We therefore named the three hubness dimensions after the metric cluster they derive from: functional connectivity core (FC core), structural connectivity core (SC core) and structural connectivity bridges (SC bridges).

Figure 1C shows the three hubness dimension mapping. Anatomically, FC core hubs are observed in the motor system, the superior parietal and the insular cortex. SC core hubs are represented by subcortical structures (thalamus, putamen and caudate) together with precentral and middle part of the cingulate cortex, while SC bridges hubs are observed at the thalamus, the precuneus, midline frontal regions, temporo-parietal junction and mesial temporal structures.

### Beyond anatomy, the three hub dimensions have distinct physiological correlates

Not only the three hub dimensions described mostly distinct anatomical regions, but also no whole-map correlation between dimensions exceeded the variogram null (maximum *ρ* = +.27 for SC core × SC bridges, *P*_BH_ = .12; and cross-modal pairs *ρ* = +.22 and −.08; Figure 2A), and the overlap of cross-modal hub sets stayed at or below the spatial null across the top 5–30 % hub parcels. The only overlap exceeding the null was between the two structural dimensions at their hub end (mean Dice of .39 vs. a null 95 % percentile of .27 at the top 22.5 % parcels, i.e., 39 % of hubs were shared within the top 36 parcels), leaving most of each hub set unshared (Figure 2B). Pairwise differences and concordance between dimensions are provided in Supplementary Fig. 3.

**Figure 2.**
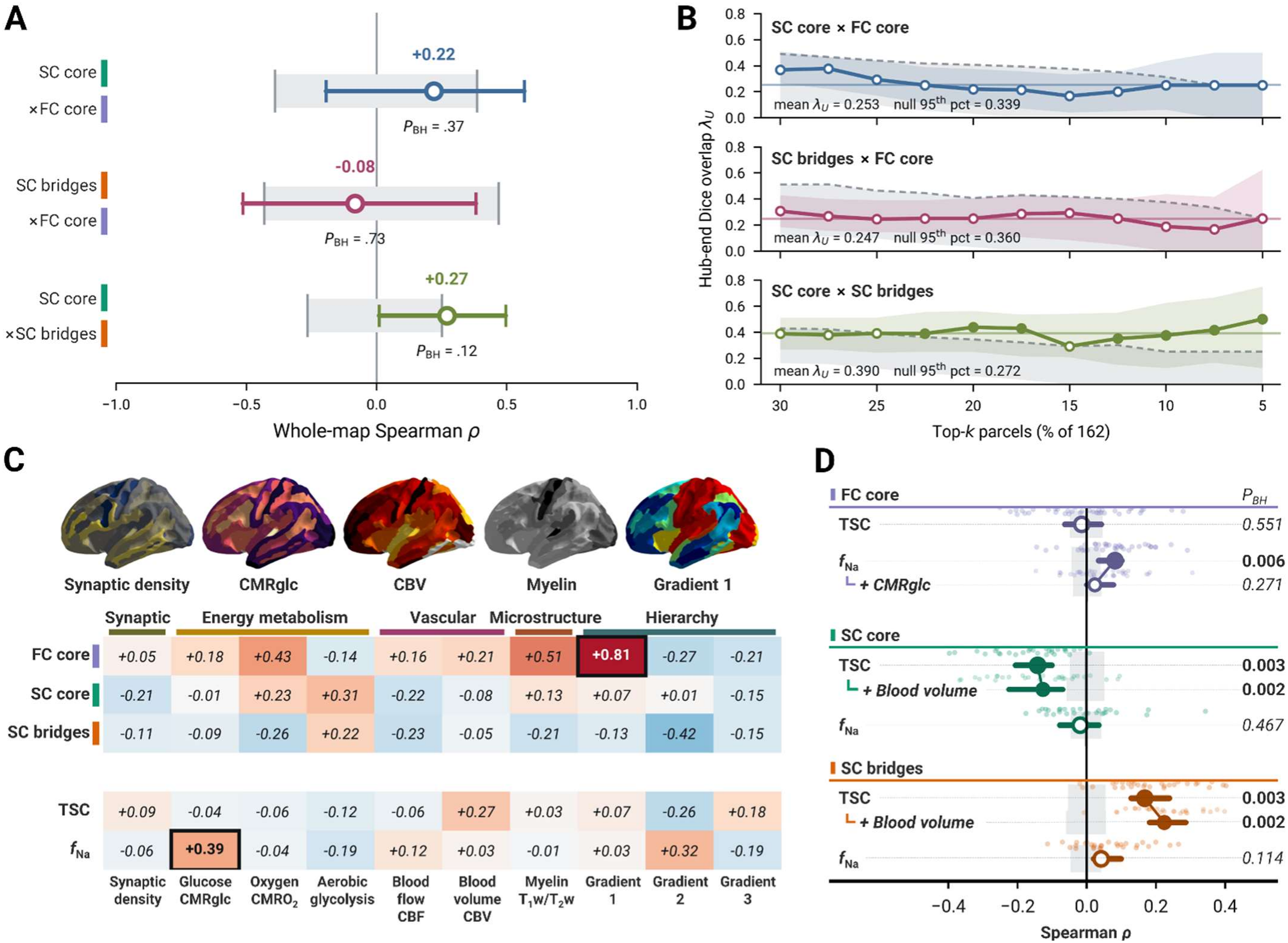
Distinct anatomy and physiological correlates of the hubness dimensions in controls. **(A)** Whole-map Spearman correlations between dimensions (circle and bar, estimate with bootstrap 95 % CI) against their variogram null (grey band, 95 % interval); none exceeds the null. (**B**) Overlap of the hub sets of two dimensions (Dice coefficient *λ_U_*) as a function of hubness (top-*k* parcels, 5–30 % of 162), with the spatial autocorrelation null band (dashed line, null 95^th^ percentile); filled circles exceed the null. Only the SC core × SC bridges pair exceeds it. (**C**) Spearman correlations of the hubness dimension maps (top; *n* = 30 controls, as in Figure 1) and of the sodium maps with normative physiological maps parcellated into the VEP atlas (bottom; *n* = 29 controls with FC, SC, and sodium data); outlined cells exceed the variogram null after BH correction. (**D**) Subject-level coupling between each hubness dimension and each sodium measure: partial Spearman correlation across parcels (controlling for CSF fraction and parcel volume), median with bootstrap 95 % CI represented with filled circle when CI excludes zero and open circle otherwise, variogram null as grey band. The rows labelled “+CMRglc” and “+Blood volume” repeat the coupling after additionally controlling for these parameters.

When looking at potential physiological correlates (Figure 2C), FC core correlated with the principal unimodal–heteromodal functional gradient (*ρ* = +.81, *P*_BH_ = .010) and showed trends toward myelin content and oxygen metabolism (respectively *ρ* = +.51 and .43, uncorrected *P_variogram_* = .036 and .015, not surviving BH correction), as expected for a BOLD-derived dimension.

Structural hub dimensions did not exceed the variogram null for any physiological map. We note only non-statistically significant trends towards aerobic glycolysis for both structural dimensions and between SC bridges hubness and the second functional gradient.

### Sodium MRI signal follows distinct hubness dimensions

In controls, the average distribution of TSC and *f*_Na_ is shown in Supplementary Fig. 5A. Against normative physiological maps (Figure 2C), we observed a correlation between *f*_Na_ and glucose metabolism (*ρ* = +.39 with CMRglc, *P*_BH_ = .010) and a trend with the second functional gradient, which separates visual from somatomotor and auditory networks (*ρ* = +.32, uncorrected *P_variogram_* = .09). On the other hand, TSC correlated only weakly with cerebral blood volume (*ρ* = +.27, not exceeding spatial null) and with none of the metabolic or microstructural maps.

At the subject level, TSC followed the structural hub dichotomy (Figure 2D). Indeed, TSC decreased with SC core hubness (median partial *ρ* = −.14, *P*_BH_ = .003) and increased with SC bridges hubness (*ρ* = +.17, *P*_BH_ = .003). On the other hand, *f*_Na_ showed a weak positive coupling with FC core hubness (*ρ* = +.08, *P*_BH_ = .006) and no coupling with either structural dimension. Controlling for each sodium measure’s strongest physiological correlate dissociated the two measures (Figure 2D): adjusting for CMRglc cancelled the *f*_Na_–FC core coupling (*P*_BH_ = .27), whereas adjusting for cerebral blood volume left both TSC–SC couplings unchanged (*P*_BH_ = .002). Therefore, *f*_Na_ may behave as a proxy of energy metabolism, while TSC reflect a distinct tissue property that is not accounted for by any of the tested vascular, metabolic, or microstructural maps.

### Focal epilepsy alters global functional synchronisation, but hubs are not preferentially targeted

The clinical characteristics of the patients are described in Supplementary Table 3. Across patients with FC or SC data, the epileptogenic network involved the temporal lobe in 60 % of documented cases (32/53), and 56 % (30/54) had MRI-negative epilepsy; mean disease duration was 19.2 years. MRI-negative epilepsy was more frequent in temporal (21/32, 66 %) than in extratemporal epilepsy (8/21, 38 %), and disease duration was longer in extratemporal cases (23.1 vs. 17.2 years). Of the 34 patients with a documented surgical outcome, 53 % were seizure-free (Engel class I), with comparable proportions in temporal (11/19, 58 %) and extratemporal epilepsy (6/9, 67 %).

At the group level, patients showed lower FC core hubness than controls (*d* = −1.60 [95 % CI −2.09, −1.17], *P*_BH_ < .001; Figure 3A). Parcel-wise, this decrease was carried by the anterior cingulate cortex and the insula, whereas amygdala and occipital regions showed higher FC core hubness in patients (Figure 3B). Neither structural dimension differed between groups (SC core *d* = −0.49 [−0.99, −0.04], *P*_BH_ = .22; SC bridges *d* = −0.44 [−0.95, 0.06], *P*_BH_ = .23).

**Figure 3.**
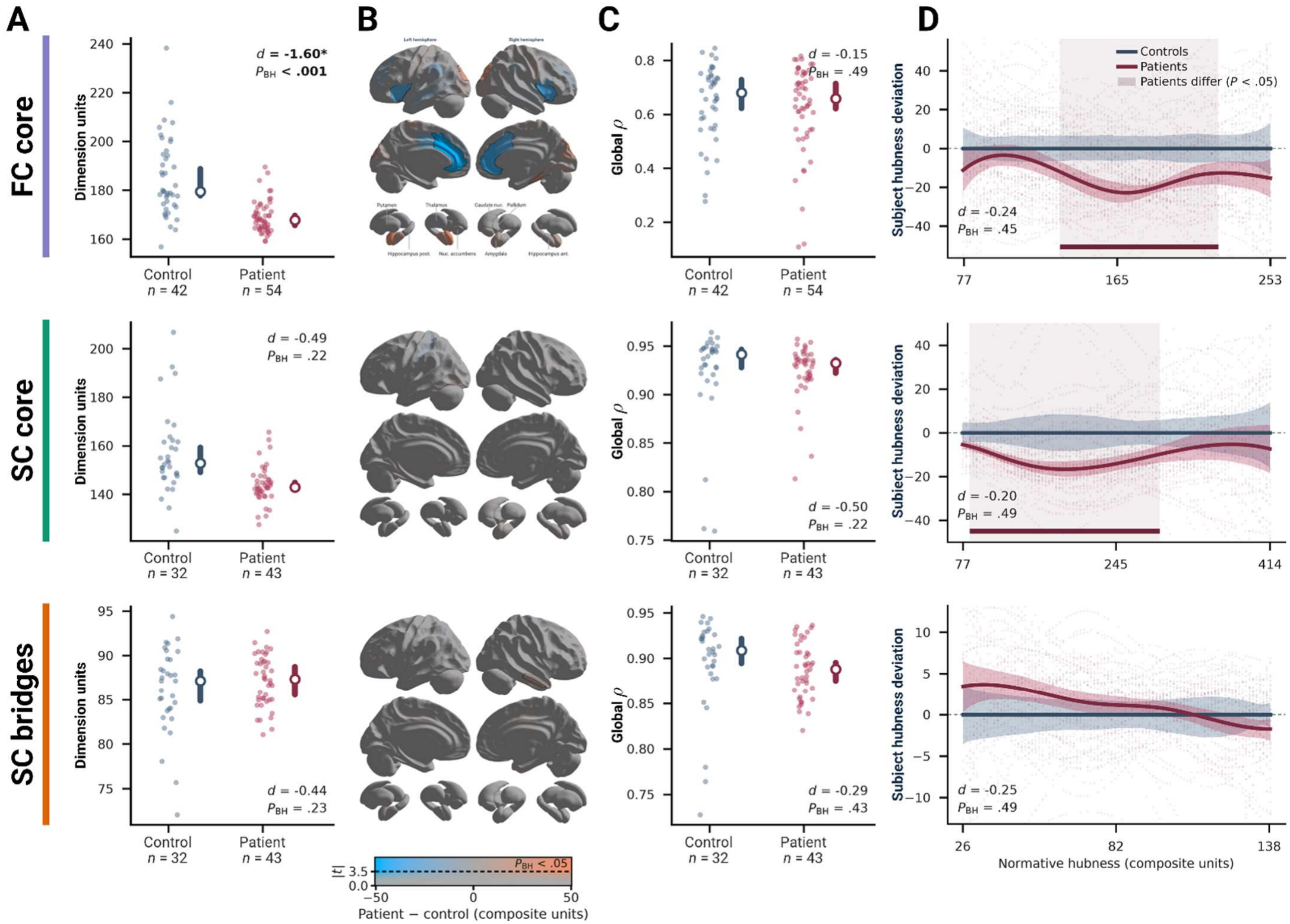
Epilepsy is associated with network reorganisation, but hubs are not particularly targeted. (**A**) Dimension-level hubness in controls and patients: each participant shown, with median and bootstrap 95 % CI; Cohen’s *d* and *P*_BH_ adjusted for age, sex, scanner (and head motion for FC core). (**B**) Parcel-wise group differences (patients − controls, composite units) per dimension; outlined parcels reach *P*_BH_ < .05 corrected for 162 parcels, and confidence is encoded by transparency (|*t*| scale). (**C**) Hub topography: Spearman correlation between each participant’s parcel ranks and the normative control map (global *ρ*). (**D**) Hub disruption: deviation of each parcel from the normative map as a function of its normative hubness (group mean of per-participant cubic splines with simultaneous 95 % bands; faint lines, individual participants); the shaded range and the horizontal bar mark the hubness regime over which patients differ from controls (*P* < .05), and *d* is the group contrast of the hub disruption index. *n* = 42 controls and 54 patients for FC dimension; *n* = 32 and 43 for SC dimensions.

Hub topography was preserved in patients. For every dimension, the rank map of each patient agreed with the normative control map as closely as those of controls did (mean *ρ* = +.66 [.62, .71] for FC core, +.93 [.92, .94] for SC core and +.89 [.88, .90] for SC bridges; group contrasts *d* = −0.15, −0.50 and −0.29, *P*_BH_ = .49, .22 and .43; Figure 3C).

Finally, we assessed whether the hubness level deviations of patients from the normative maps were concentrated on the hubs by plotting each parcel’s deviation against its normative hubness (Figure 3D). Hubs of every dimension did not appear particularly targeted since the deviation was maximal in the low (SC core) to mid-range (FC core) of the hubness hierarchy and spared the top-ranking regions, and the Achard’s hub disruption index did not differ between groups (SC core *d* = −0.20, FC core *d* = −0.24 and SC bridges *d* = −0.25).

### Epileptogenicity is not preferentially associated with hubness

In SEEG-explored patients (*n* = 20 with FC data, *n* = 28 with SC data), the hubness of EZ parcels did not rank higher than explored PZ or NIZ parcels on any hub dimension (Figure 4A-C). Likewise, for each explored parcel, the odds of being labelled as NIZ, PZ or EZ did not depend on its hubness percentile (Figure 4D-F): the share of each label was flat across the hubness range, and every odds ratio (0.98–1.03) lay closer to 1 than the smallest effect detectable at 80 % power (1.06 per 10 percentile points).

**Figure 4.**
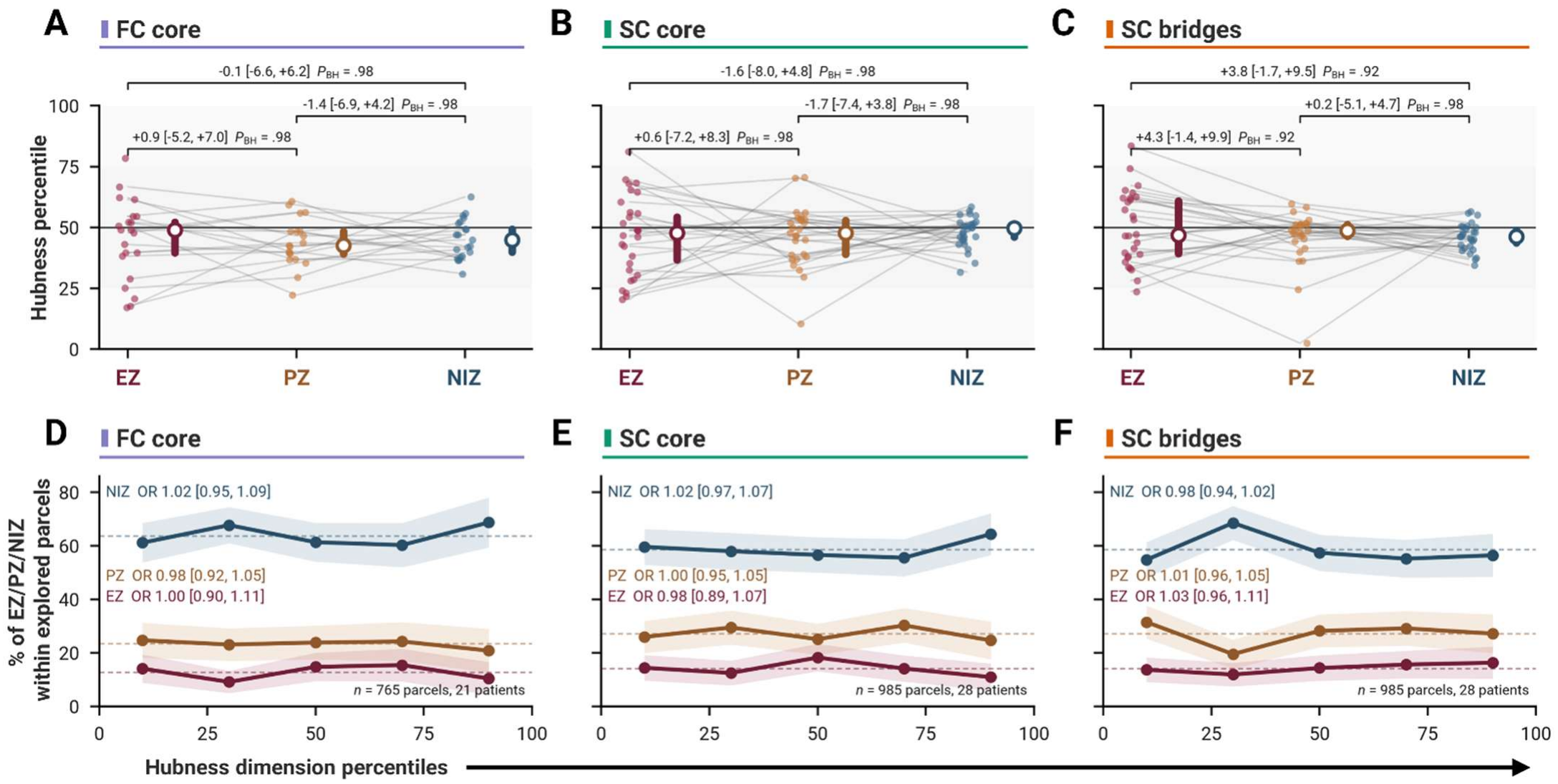
Hub regions are not particularly associated with epileptogenicity. **(A-C)** Mean within-participant hubness percentile of EZ, PZ and NIZ parcels for each dimension (explored parcels only): one dot per participant, median with bootstrap 95 % CI, grey band, null range; brackets give paired zone differences in percentile points with 95 % CI and *P*_BH_. **(D-F)** Proportion of each SEEG-defined zone within 20-point bands of hubness percentile, with binomial 95 % bands; dashed lines, overall share of each label; OR, odds ratio per 10 percentile points [95 % CI] from a cluster-robust logistic model, all below the minimum detectable OR at 80 % power (1.06). *n* = 765 parcels from 21 patients (FC) and 985 parcels from 28 patients (SC). EZ/PZ/NIZ: epileptogenic, propagation, non-involved zones.

### Sodium homeostasis is globally altered in focal epilepsy, and *f*_Na_ uncouples from structural connectivity core

As previously reported,^65,37,31^ patients showed a global increase of TSC (*d* = +0.62, *P* = .010) and a decrease of *f*_Na_ (*d* = −0.71, *P* = .003) relative to controls (Supplementary Fig. 5A-C). Within SEEG-defined zones, the TSC increase was largest in the EZ (median z = +0.70, *P_BH_* = .002), whereas the *f*_Na_ decrease was not specific to any zone (Supplementary Fig. 5D and E).

Both TSC-hubness couplings observed in controls were preserved in patients (Figure 5A): TSC remained anticorrelated with SC core and correlated with SC bridges hubness, with no statistically significant group difference (SC core: *d* = +0.62, *P_BH_* = .15; SC bridges: *d* = −0.22, *P_BH_* = .49). In contrast, the coupling of *f*_Na_ with SC core hubness, absent in controls, became negative in patients (*d* = −0.99, *P_BH_* = .006; Figure 5B), whereas the *f*_Na_–FC core coupling only tended to weaken (*d* = −0.68, *P_BH_* = .055) and the *f*_Na_–SC bridges coupling was unchanged (*d* = +0.07, *P_BH_* = .82).

Because SC core hubness itself did not differ between groups, this new anticorrelation could reflect either an increase of *f*_Na_ at the low end of the structural hierarchy or a decrease at its top. The role-shift analysis favoured the former (Figure 5C): *f*_Na_ deviation decreased across quintiles of SC core rank shift (trend coefficient −0.08, *P_BH_* < .001), being highest in the 20% of parcels most demoted from the structural core and lowest in the parcels that gained core rank. TSC deviation showed no such gradient on any dimension, and *f*_Na_ showed none for FC core or SC bridges (trend coefficients 0.01 and −0.04, *P_BH_* = .79 and .08).

**Figure 5.**
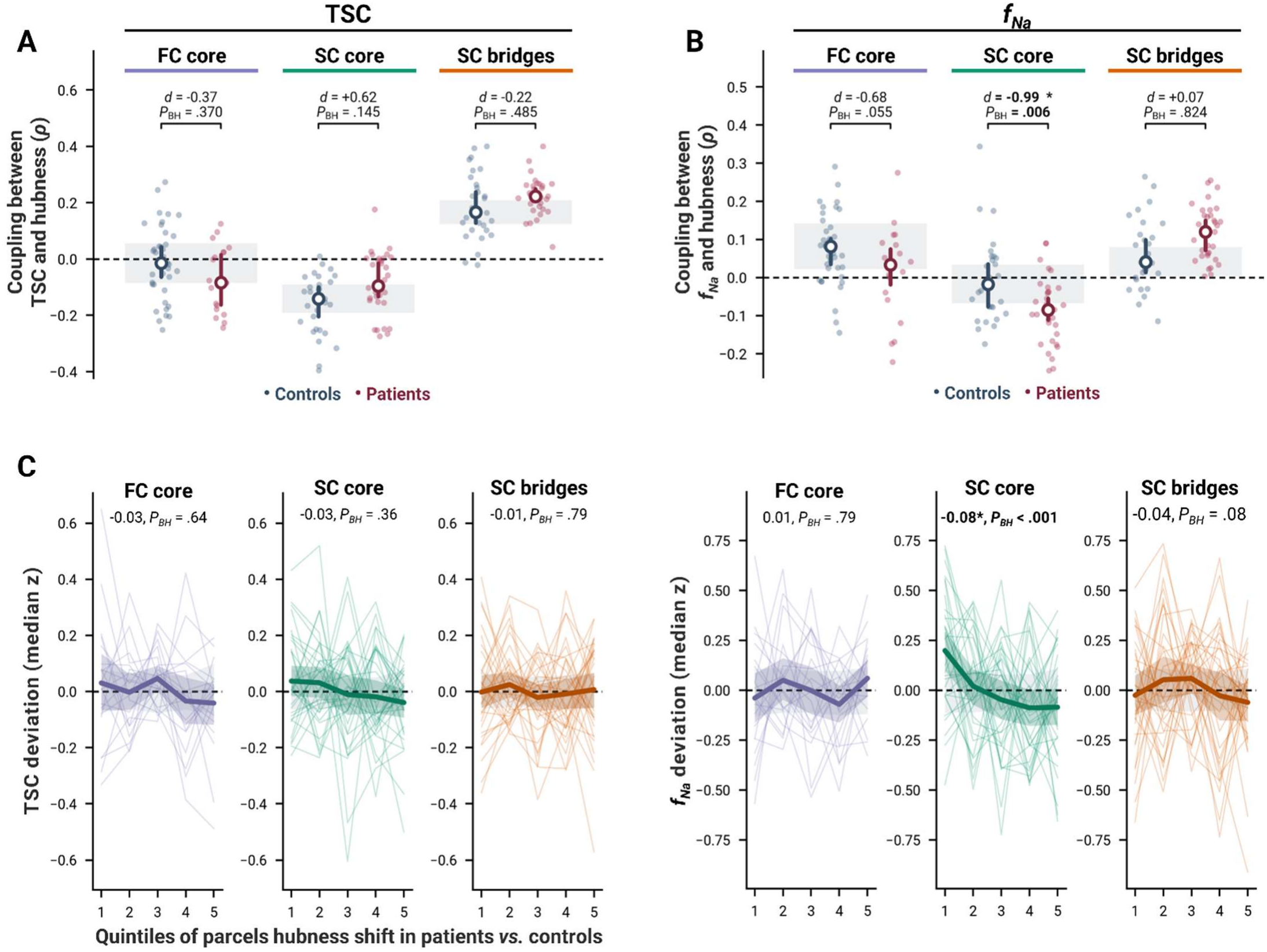
In focal epilepsy, *f*_Na_ increases in the parcels losing structural core rank. **(A, B)** Subject-level coupling between hubness and TSC (**A**) or *f*_Na_ (**B**) in controls and patients for each dimension: partial Spearman correlation across parcels (controlling for CSF fraction and parcel volume), each participant shown, median with bootstrap 95 % CI, grey band: variogram null. (**C**) Within-patient association between the role shift of each parcel (patient rank minus normative rank on a dimension, in quintiles from 1, the 20 % most demoted parcels, to 5, the 20 % most promoted parcels) and its sodium deviation from controls (median z-score), for TSC (left) and *f*_Na_ (right): thin lines, individual patients; bold line and band, group mean with bootstrap 95 % CI; the linear trend coefficient and its *P*_BH_ are given in each panel. *n* (controls/patients) = 37/20 (FC core), 29/33 (SC dimensions).

### A candidate link between structural bridges hub reorganisation and surgical outcome

The FC core level decrease observed in patients was present regardless of epilepsy type, lateralisation of the EZ, the presence of MRI-visible lesion, or post-surgical outcome (*d* = −0.78 to −1.66, all 95 % CIs excluding zero; Figure 6).

**Figure 6.**
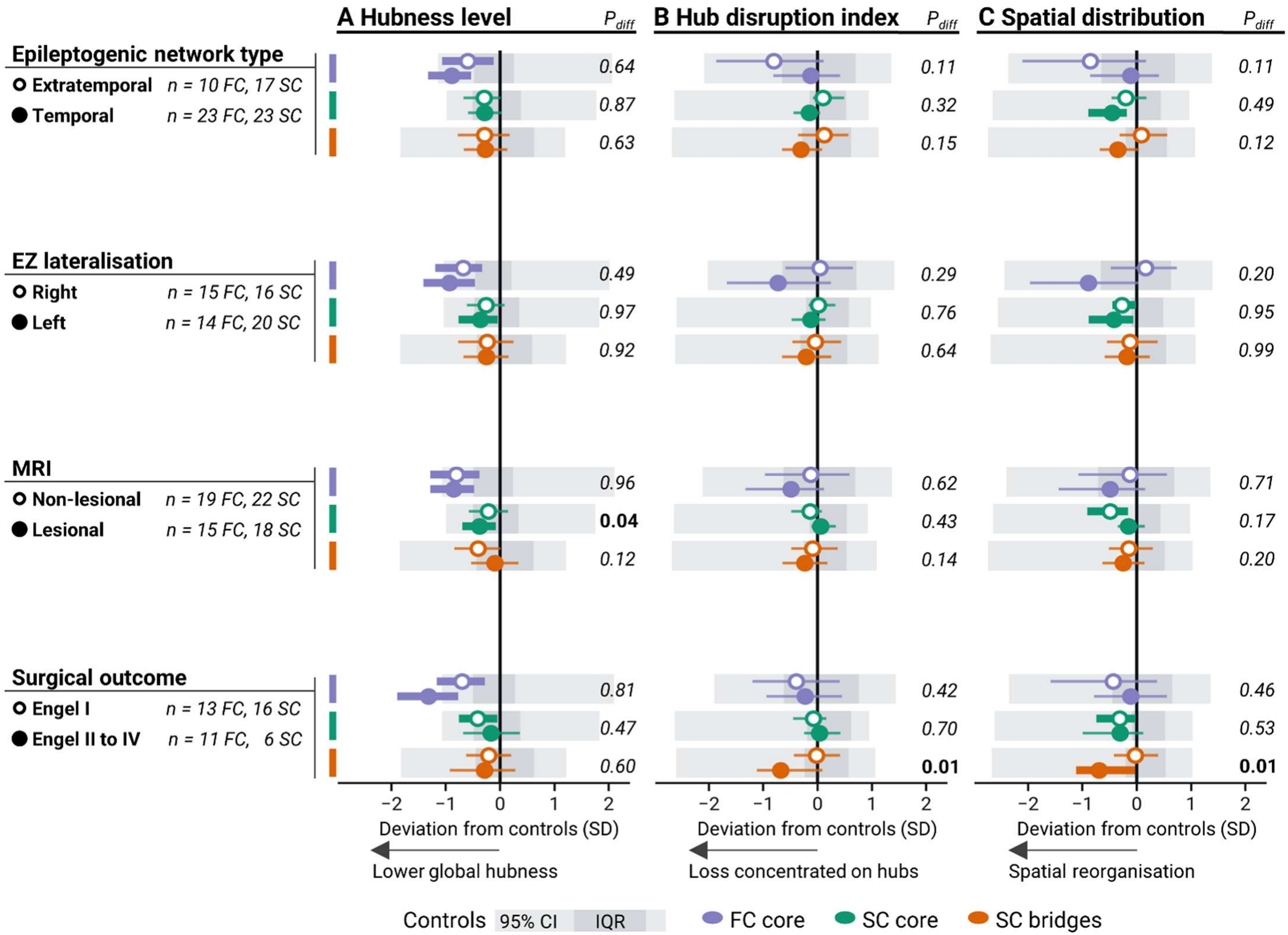
Hubness alterations in patients by clinical feature. Deviation of patients from controls on each dimension, expressed in control standard deviation units (Cohen’s *d* with BCa 95 % CI, adjusted for age, sex, scanner, and head motion for FC core). *n* per stratum is given for the FC and SC dimensions. Thick bars mark intervals that exclude zero. *P*_diff_ is the uncorrected *P*-value of the difference between the two subgroups. Patients with bilateral seizure onset (*n* = 4) are omitted.

Patients with MRI-visible lesions showed more global alteration in SC core hubness than patients with MRI-negative epilepsy (*d* = −0.56 [−1.04, −0.11] vs. −0.33 [−0.85, +0.22], *P* = .039). Within operated patients with SC connectomes, SC bridges hubness differed by surgical outcome in both hub disruption index (difference 0.75 control SD, *P* = .013; Figure 6B) and topography (0.77 control SD, *P* = .006; Figure 6C). All *P* are uncorrected across 36 subgroup comparisons, and none survives BH correction (*P_BH_* = .46, .23 and .21 respectively). The surgical outcome effect was carried by patients not seizure-free after surgery (Engel II–IV, *n* = 6, against *n* = 16 Engel I) who had an SC bridges topography deviating from controls (*d* = −0.72 [−1.17, −0.03]), whereas Engel I patients were control-like (*d* = −0.03 [−0.47, +0.44]). However, the interval clears zero only marginally on six patients: we therefore report it as a candidate signal to further explore rather than an established association.

## Discussion

Twenty centrality metrics computed on structural and functional connectomes of healthy controls reduced to three empirical hubness dimensions (FC core, SC core, and SC bridges) with distinct anatomy and physiological correlates. The two sodium MRI measures followed this dissociation: *f*_Na_ was coupled with FC core hubness through glucose metabolism, whereas TSC distinguished the two structural dimensions. In patients, the SC and FC network were reorganised in the middle and low ranges of the hierarchy rather than at the hubs themselves, ionic homeostasis was perturbed in parcels losing structural core rank, and hubness was not associated with epileptogenicity.

### Empirical hubness collapses theoretical definitions

In our study, the twenty metrics used to rank regional centrality did not behave as independent descriptors but as three. The first split followed modality. In correlation-based FC networks, every metric, including those designed to capture segregation (clustering) or between-module integration (participation), was collinear with strength (i.e., weighted degree). This is expected since correlation is transitive: a region strongly correlated with many others necessarily belongs to dense triangles and is connected to several modules, so that clustering, path and participation measures inherit its connection strength rather than adding information.^66,26^ In our study, FC strength alone captured this dimension almost entirely (*r* = +.96 with the FC core composite), as did SC strength for the SC core (*r* = +.99; Figure 1B), whereas SC bridges were only captured by participation coefficients, which is a behaviour already described in these network types.^26^ The sign reversal of the clustering coefficient between FC (positive) and SC (negative) illustrates how the same metric measures different concepts in the two network types.^67^ In tractography-based SC networks, by contrast, participation coefficients separated from strength-based metrics: a region can constitute a heavily wired core node without being a bridge between modules, and conversely. Structural-based betweenness centrality followed strength, placing structural path-based centrality with wiring rather than with bridging.

Three consequences follow. First, classic graph theory definitions of hubness such as the one proposed by Guimerà and Amaral^23^ may not be appropriate to study a brain network depending on how its graph model was generated.^26^ Second, “hub” claims are not interchangeable across studies and modalities: in the same brains, a functional hub identified from BOLD correlations and a structural hub identified from streamline counts are mostly different regions, in line with the partial structure–function correlation of macroscale networks.^68^ And last, within the structural connectome, the SC core and SC bridges overlap only partially, essentially through the thalamus: hubs defined by participation metrics^28^ or composite strength- or path-based scores^27^ describe two dimensions with distinct anatomy and physiology.

The thalamus was the main subcortical region where both structural dimensions converged, even after parcel-volume residualisation (Supplementary Fig. 3B). Deep nuclei, on the other hand, ranked low on FC core hubness, and would be missed by functional or cortical-only connectomes. This matters in focal epilepsies, in which the thalamus is involved during seizures in most explored patients and its epileptogenicity relates to the extension of the epileptogenic network and to surgical failure,^69,70^ which was recently associated with modifications of volume, relaxometry and sodium homeostasis by multiparametric 7 T MRI.^71,72^

### Hubness dimensions and sodium signal follow distinct physiological identities

The three hubness dimensions we describe here differ in their physiological correlates. The FC core followed the principal unimodal-heteromodal gradient^63^ and tended to co-localise with myelin content^73^ and oxygen consumption. Because this dimension derives from the BOLD signal, whose amplitude scales with oxidative metabolism and whose correlation structure is organised along this gradient, these associations are partly tautological; we regard them as a positive control showing that the processing chain preserved the expected physiology, in agreement with the previously reported coupling between glucose metabolism and the degree of functional connectivity.^29^ The structural dimensions, in contrast, did not exceed the spatial null for any tested physiological map; their most consistent trend, shared by both, was towards aerobic glycolysis, a metabolic mode associated with synapse formation and growth,^74^ which would be consistent with the wiring-cost hypothesis.

Sodium homeostasis measures TSC and *f*_Na_, however, showed distinct associated features. First, *f*_Na_ correlated with glucose metabolism and FC core hubness. The latter association disappeared once glucose metabolism was accounted for. Because the Na^+^/K^+^-ATPase consumes most of the ATP produced in grey matter to restore the sodium gradients dissipated by synaptic currents and action potentials,^75,76^ this supports *f*_Na_ as a proxy of energy-dependent ionic homeostasis. TSC instead followed the structural hubness dichotomy (lower in SC core hubs and higher in SC bridges hubs) and this tissue property was not explained by blood volume, myelin, synaptic density, or metabolism. Because TSC is a bulk measure reflecting intra- and extracellular (including vascular) sodium, its global increase in patients appears to be a sensitive but non-specific marker compatible with several pathological mechanisms, including osmotic gradient failure, expansion of the extracellular space with cell loss and gliosis, microglial infiltration or mitochondrial dysfunction.^77,78^

### Focal epilepsies disrupt the whole network, not specifically hubs

Applying the condensed hubness measures to a focal epilepsy cohort then showed a global reduction of FC core hubness in patients, especially in the anterior cingulate cortex and insula, contrasting with a relative increase in the amygdala, which is in line with previous literature.^79^ However, the regions of highest hubness in each dimension were not the regions where patients deviated most from controls. Deviations concentrated in the middle range of the functional hubness hierarchy and at the low end of the structural one. This is the opposite of the hub vulnerability hypothesis and the hub-centered atrophy reported in epilepsy,^5,16^ and better supports the idea that the SC core provides a robust backbone of structural connections, while less redundant connections are the first to be reorganised.^20,21^ This is also in line with the increased redundancy recently observed in the epileptogenic networks using higher-order functional connectivity analyses.^80^

An explanation of this apparent discrepancy is that studies describing focal epilepsy as a disease of hubs do not measure the same vulnerability as we did. The hub-centred pattern reported in large cohorts relates the regional distribution of grey matter atrophy in patients to the hubness of normative connectomes derived from healthy individuals:^5,16^ it shows where cumulative structural damage concentrates, whereas we assessed how the patients’ own network organisation and ionic homeostasis deviates. Other studies focus on hubs within a subnetwork of selected structures, such as the hippocampus, amygdala and entorhinal cortex in mesial temporal lobe epilepsy, or will define hubs with different definitions and modalities.^81,82^ These approaches address complementary questions, and their findings are not mutually exclusive.

Moreover, hub regions were not preferentially epileptogenic. Whichever modality defined them, the hubness of the EZ did not exceed that of the PZ or NIZ, and the odds of a parcel being epileptogenic did not change with its hubness. This result suggests that epileptogenicity depends on physiological properties of the involved regions (lesional or microstructural abnormalities, cellular excitability, or the ionic disturbances measured here) and on their organisation into an epileptogenic network, rather than on their topological position (there is no “topological vulnerability”).

### Revisiting sodium signature of epileptogenic tissue

Our sodium findings both confirm and refine earlier work. The global increase of TSC in patients, with a gradient culminating in the epileptogenic zone, reproduces the pattern reported in previous studies from our group,^65,37,31^ and is consistent with structural or metabolic disturbances extending far beyond the epileptogenic zone.^18^ We also previously described an increased TSC in structural connectome hub regions when defining them based solely on the van den Heuvel composite hub score.^27,31^ Adding participation-based metrics in the current work refined this effect, showing that the increase of TSC was carried more by SC bridges than SC core hubs.

On the other hand, we did not confirm the specific increase of *f*_Na_ within the EZ previously reported. Since the relaxation depends on the molecular environment or ions, *f*_Na_ may be sensitive to the dynamics of ionic exchanges, and it may fluctuate with interictal activity (as glucose consumption) or with the time elapsed since the last seizure,^65,83^ which are not accounted for in this study.

### Homeostatic disruption at the periphery

In patients, *f*_Na_ was anticorrelated with SC core hubness, whereas both TSC–hubness couplings were preserved, in line with our previous study.^31^ Since SC core hubness itself did not differ between groups, this new anticorrelation could arise from either an increase of *f*_Na_ at the bottom of the structural hierarchy or a decrease at its top (for example, thalamic hypometabolism). The role-shift analysis favours the former: the parcels most demoted from the structural core carried the highest *f*_Na_ deviations, whereas parcels with preserved or gained rank showed none. Energy-dependent ionic homeostasis therefore appears perturbed at the reorganised periphery of the network rather than at its hubs, mirroring the topological findings.

### Structural bridges hubs and clinical correlates

Finally, hub reorganisation may carry relevant clinical information: patients not seizure-free after surgery (Engel II–IV) showed an anatomical reorganisation of SC bridges hubs, whereas Engel I patients had control-like bridges. Given the small subgroup (*n* = 6) and the absence of correction across subgroup comparisons, we regard this association as a candidate marker of surgical outcome to be tested in larger cohorts.

## Limitations

First, the multimodal nature of this study conducted within a clinical setting led to a high number of exclusions due to acquisition and post-processing issues (patient’s movement, segmentation, or registration), which required quality check at each step of the anatomical, DWI, rs-fMRI, sodium and SEEG pipelines. Data quality was therefore ensured at the cost of analysis-specific samples with unequal sizes.

The hubness dimensions we described considered tractography- and Pearson-based rs-fMRI networks within the VEP atlas resolution. We did not use partial correlations since the number of TRs retained after concatenating runs and motion censoring was of the same order as the number of parcels (*n/p* ≈ 1–2.5 for *p* = 162), leading to an unstable precision matrix. Therefore, their generalisability to other network models (in particular using advanced functional connectivity methods, or covariance-based structural connectivity) and parcellation schemes remains to be shown.

Correlations with normative physiology maps were conducted only within healthy controls. The maps we used are group-level atlases derived from healthy individuals, whereas the epileptogenic and propagation zones are located differently in each patient, and the parameters they describe (notably synaptic density, perfusion and glucose consumption) are themselves altered in epileptogenic regions. Correlating patients’ hubness or sodium maps with these atlases would therefore blur the individual topography of the disease with that of normal physiology. Extending this approach to patients would require individual physiological measurements, such as FDG-PET acquired during the presurgical evaluation.

## Data availability

Anonymised data can be made available by the corresponding author upon reasonable request and within a data-sharing agreement.

## Acknowledgements

The authors thank Jacob Knight for insightful discussions and methodological advice. This work was performed by a laboratory member of France Life Imaging network (grant ANR-11-INBS-0006) and of the NeuroMarseille and Marseille Imaging Institutes funded by the French government under the ‘France 2030’ investment plan managed by the French National Research Agency (references: ANR-16-CONV-000X/ANR-17-EURE-0029 and AMX-19-IET-002).

