## Supplementary material for "Which hubs pay the cost? Dimensions of hubness and ionic homeostasis signature in focal epilepsies"

______


Gauer et al.

**Supplementary Fig. 1 | Available modalities and exclusion reasons for controls and patients**. **(A)** Availability of fully processed and quality-checked tractography-based connectomes (DWI), resting-state fMRI connectomes (Func) and sodium maps (Sodium). **(B)** Exclusion reason for each imaging modality or SEEG for patients and controls. Lighter shades of each colour indicate control subjects. Note that anatomical processing (VEP atlas parcellation) was a prerequisite for processing other modalities. **(C)** Total number of controls (left) and patients (right) with data available for analysis for every modality combination are indicated for each row. Colour indicates the scanner used for the subject.

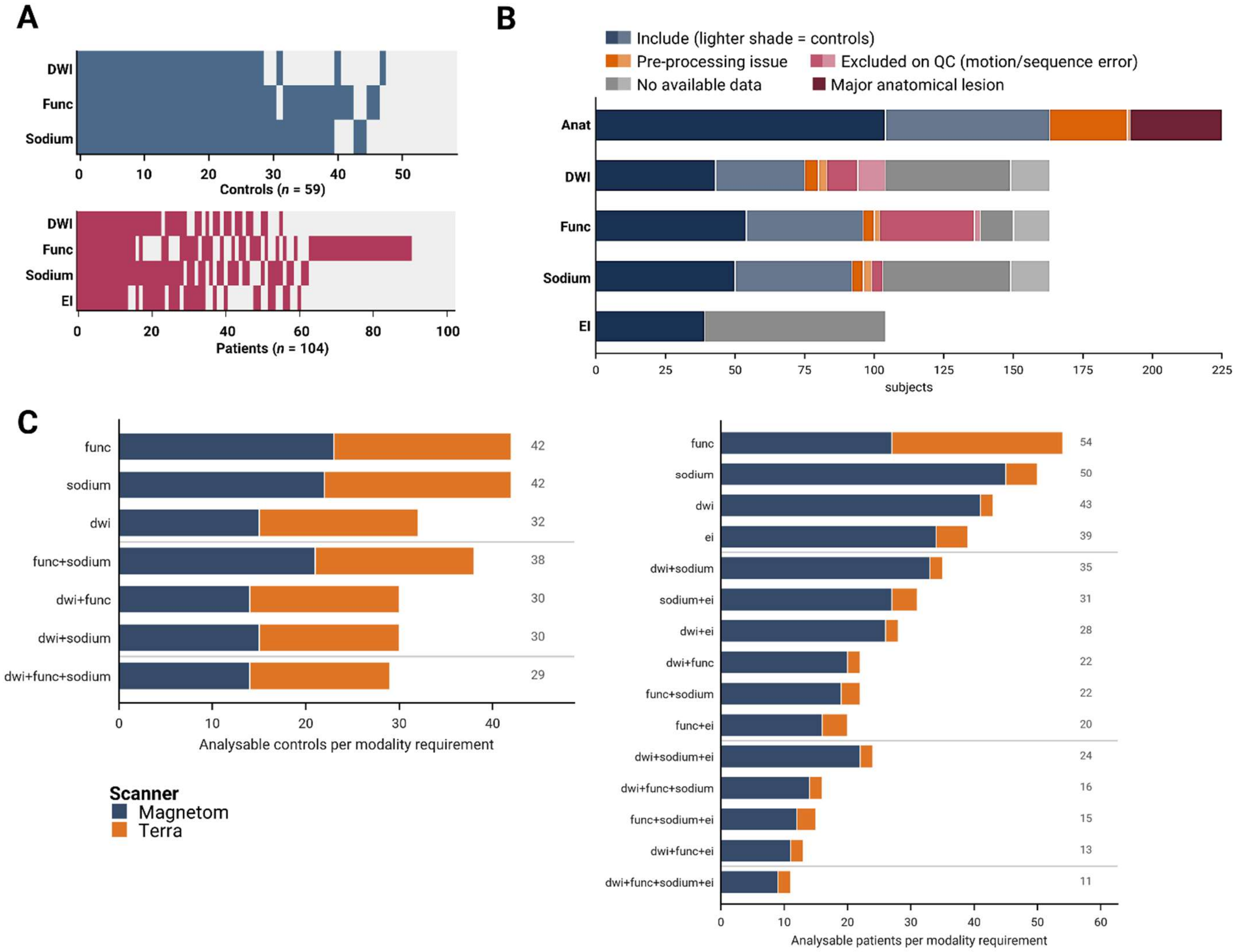

### Supplementary Methods

#### MRI acquisition.

All participants were scanned on one of two successive whole-body 7 T MRI systems: a Magnetom Step 2 (Siemens Healthineers; 60 patients, 34 controls), later replaced by a Terra (Siemens Healthineers; 44 patients, 25 controls). A scan session started by the acquisition of anatomical, diffusion-weighted and resting-state functional MRI using a $^{1}H$ 1Tx/32Rx coil (Nova Medical, Wilmington, USA), followed by a short pause to allow for switching to a dual-tuned $^{23}Na$/$^{1}H$ QED birdcage coil for sodium acquisition.

***Anatomical $T_1$w imaging*** consisted of a 3D Magnetization Prepared with 2 Rapid Acquisition Gradient Echoes (3D-MP2RAGE)[1] ($TR_{MP2RAGE}$ = 5000 ms, TI1/TI2 = 900/2750 ms, $\alpha_1/\alpha_2$ = 6°/5°, $TR_{GRE}$ = 7.4 ms, TE = 3.13 ms, isotropic voxel size = 0.6 mm, FOV = 240 mm, matrix 402 × 402, GRAPPA = 2, TA ≈ 10 min), acquired after an automatic $B_0$ shimming procedure, together with a whole-brain $B_1^+$ map derived from a spin-echo-based sequence by assessing the ratio of consecutive spin and stimulated echoes.[2]

***Diffusion-weighted imaging (DWI)*** was conducted using two 2D-Spin-Echo Echo-Planar Imaging (EPI) sequences with opposite phase-encoding directions (80 directions, b = 1000 and 2000 $s/mm^2$, 13 interleaved b = 0 volumes, isotropic voxel size = 1.12 mm, TA ≈ 11 min per direction).

***Resting-state functional MRI (rs-fMRI)*** comprised two runs with opposite phase-encoding directions using a multiband Gradient-Echo-EPI sequence (on Magnetom/Terra systems respectively: TR = 1000/1080 ms, TE = 22/25.2 ms, multiband factor = 5, GRAPPA = 2, 114/124 phase-encoding steps, true echo spacing = 0.64/0.70 ms, flip angle = 38°, 85 slices, voxel size = 1.8 × 1.8 × 1.6 mm [Magnetom] or 1.6 mm isotropic [Terra], TA ≈ 3/4 min), during which participants were asked to think of nothing and keep their eyes closed.

***Sodium MRI ($^{23}Na$ MRI)*** used a multi-echo density-adapted radial 3D projection–reconstruction pulse sequence (TR = 120 ms, 10000 spokes, 384 radial samples/spoke, isotropic voxel size = 3 mm). Taking into account a 5 ms readout, the sequence was applied three times to obtain 24 TEs from 0.20 to 70.78 ms ($1^{st}$ acquisition: 0.20, 9.70, 19.20, 28.70, 38.20, 47.70, 57.20, 66.70 ms, $2^{nd}$ acquisition: 1.56, 11.06, 20.56, 30.06, 39.56, 49.06, 58.56, 68.06 ms, $3^{rd}$ acquisition: 4.28, 13.78, 23.28, 32.78, 42.28, 51.78, 61.28, 70.78 ms), total TA ≈ 30 min. Calibration of brain sodium concentrations used, as external reference, six tubes positioned in the field of view in front of the subject’s head and filled with 2 % agar gel and sodium at 25 (×2), 50, 75 (×2) and 100 mM.[3]

#### Resting-state fMRI preprocessing

Functional data were preprocessed using fMRIPrep v20.2.3,[4] based on Nipype v1.6.1.[5] For each of the two rs-fMRI runs, a reference volume and its skull-stripped version were generated using a custom methodology of fMRIPrep. A $B_0$ fieldmap was estimated from the two EPI references with opposing phase-encoding directions with AFNI’s (v16.2.07) *3dQwarp*.[6] Based on the estimated susceptibility distortion, a corrected EPI reference was calculated for co-registration with the anatomical T1w reference using FreeSurfer’s *bbregister* with six degrees of freedom.[7]

Head-motion parameters with respect to the BOLD reference (transformation matrices, and six corresponding rotation and translation parameters) were estimated before any spatiotemporal filtering using *mcflirt* (FSL 5.0.9).[8] BOLD runs were slice-time corrected using *3dTshift* from AFNI.[6] The BOLD time series were resampled into MNI152NLin6Asym standard space. Confounding time series were calculated from the preprocessed BOLD: framewise displacement (FD), the temporal derivative of root-mean-square variance (DVARS) and three region-wise global signals. FD was computed using two formulations, following Power (absolute sum of relative motions)[9] and Jenkinson (relative root-mean-square displacement between affines).[8] FD and DVARS were calculated for each run using their implementations in Nipype. The three global signals were extracted within the CSF, the white matter and the whole-brain masks. The head-motion estimates were placed within the corresponding confounds file, and the confound time series derived from head motion and global signals were expanded with their temporal derivatives and quadratic terms.[10] Frames exceeding FD = 0.3 mm were annotated as motion outliers. All resamplings were performed in a single interpolation step by composing all transformations (head-motion transform matrices, susceptibility distortion correction, and co-registrations to anatomical and output spaces) using *antsApplyTransforms* (ANTs) with Lanczos interpolation to minimise the smoothing effects of other kernels.[11]

#### Diffusion MRI processing

DWI images were denoised and corrected for Gibbs artefacts and image bias using MRtrix3. Echo-planar distortions were corrected with FSL’s topup using the interleaved b0 images of opposite phase-encoding directions, and eddy currents were corrected with the eddy tool (http://fsl.fmrib.ox.ac.uk). Anatomical MP2RAGE images were co-registered to DWI images (ANTs v4.9). Tractography used iFOD2 algorithm with anatomically constrained tractography, 10 million streamlines seeded and cropped at grey-white matter interface, with a minimum length of 10 mm and maximum of 250 mm.

#### Sodium MRI processing

Multi-echo sodium images were processed with SPM12 following a previously described method.[3,12] Each TE volumes was denoised with a Rician filter and aligned to correct for motion. TSC and $f_{Na}$ maps were generated by fitting each voxel’s sodium signal intensity with a bi-exponential model:

$$Signal = \sqrt{\left[A^2 \left(f_{Na} \cdot e^{\frac{-TE}{T2^*_{short}}} + (1 - f_{Na}) \cdot e^{\frac{-T}{T2^*_{long}}}\right)^2 + Ric^2\right]}$$

where A is an amplitude scaling term, $f_{Na}$ is the sodium signal fraction of the short $T_2*$ decay component, and Ric refers to a Rician noise-related scaling parameter.[13] This model yields voxel-wise estimates of the short and long $T_2*$ relaxation components ($T_2*_{short}$, $T_2*_{long}$) and their relative signal contributions. From the extrapolated intercepts of the decay cuves, we computed the corresponding magnetization values: $M_{0,SF} = A \cdot f_{Na}$ and $M_{0,LF} = A \cdot (1 - f_{Na})$.

The signal was normalised relative to the signals from the reference tubes. For each calibration tube, monoexponential fits of the multi-TE signal were used to estimate $M_0$ and $T_2*$ values.[14] A linear calibration curve was then generated between measured $M_0$ values and the known sodium concentrations of the tubes, enabling conversion of the *in vivo* magnetization parameters $M_{0,SF}$ and $M_{0,LF}$ into quantitative sodium concentration estimates ($Na_{SF}$, $Na_{LF}$). TSC was then calculated by taking the sum of $Na_{SF}$ and $Na_{LF}$, while $f_{Na}$ was defined by the ratio between $Na_{SF}$ and TSC. A graphical summary of the procedure is available in a previous study of our group.[14]

The $T_1$w images were segmented to generate a CSF probability map (SPM), and $T_1$w images and the associated VEP atlas parcellation were coregistered to the TSC and $f_{Na}$ maps (ANTs). The CSF map was resampled to lower sodium resolution with linear interpolation and the atlas with label-preserving interpolator (ANTs *genericLabel*). Sodium voxels with a CSF probability $> 0.1$ were excluded from the parcels, and for each subject the mean TSC and $f_{Na}$ of each VEP atlas parcel were computed.[12]

#### Hubness dimensions: clustering, number of families and composite maps

***Group maps.*** The 20 centrality metrics (Supplementary Table 1) were computed in the 30 controls with both connectomes. For each metric, the 162 parcel values of each participant were rank-transformed within subject (average ranks for ties), averaged across participants and re-ranked, yielding one group map per metric.

***Hierarchical clustering.*** The Spearman correlation $\rho$ between the 20 group maps was converted into the distance $d = 1 - |\rho|$, so that strongly anticorrelated metrics (*e.g.,* clustering coefficients, whose hubness direction is inverted) were considered close. Metrics were clustered by agglomerative hierarchical clustering with average linkage (UPGMA; *scipy.cluster.hierarchy.linkage*),[15] and partitions into $k = 2$ to 10 families were obtained by cutting the dendrogram (*fcluster, maxclust* criterion). The optimal $k$ was chosen by stability under participant resampling:[16,17] The 30 controls were resampled with replacement 500 times, the group maps, distances and dendrogram were recomputed and cut at each $k$, and the agreement with the full-sample partition was measured by the adjusted Rand index (ARI). A lower bound on $k$ was set by a parallel analysis against 1000 spatially autocorrelated null geometries, each built from one variogram-matched surrogate map per metric (BrainSMASH)[18], which retained two components (71.4 % of the variance together, against 32.7 % under the null, $P < .001$). Among $k \geq 2$, we adopted the smallest $k$ whose mean ARI was within 0.01 of the maximum. This rule selected $k = 3$ (mean ARI 1.00; 0.95 at $k = 2$), a partition in which every pair of metrics was co-assigned in 100 % of resamples within families and in none between families.

***Composite maps.*** Within each family, the first principal component of the $z$-scored, sign-oriented member group maps was obtained by singular value decomposition. It explained 80.7 %, 79.7 % and 73.2 % of the variance of the FC core, SC core and SC bridges families, respectively, and was oriented so that it correlated positively with the hub-oriented group map of the member with the largest absolute loading (FC eigenvector centrality, SC strength and SC participation coefficient with group partition, respectively). The loadings were estimated once in controls and used as fixed weights for both controls and patients. For analyses of hubness level, topography and hub-dependent disruption, each member metric map was divided by its standard deviation across control participants and parcels, without centring, so that the participant’s global hubness level was preserved in the weighted sum; for rank-based analyses (sodium–hubness coupling), the weighted sum was computed on within-subject ranks. The robustness of the partition to the scanner was assessed by correlating the similarity matrices computed separately in Magnetom ($n = 14$) and Terra ($n = 16$) controls, and comparing this correlation with 500 random splits of the same sizes.

### Supplementary Table 1 | Centrality metric definitions

Notation follows Fig. 1. SC, tractography-based structural connectome; FC, resting-state functional connectome; dFC, dynamic functional connectivity. “Edges” indicates the weights on which the metric is computed and “Modules” the partition used by module-based metrics: *subj*, subject-specific partition; *grp*, fixed group-level partition derived from healthy controls. Full definitions, formulas and interpretations are given below. Refs. List the references for the computation of a metric and its application to SC and/or FC networks.

| Notation | Metric | Edges | Modules | Refs. |
| --- | --- | --- | --- | --- |
| **Structural connectome (10 metrics)** | | | | |
| $Str_{\text{SC}}$ | Strength | SC weights | – | [19–21] |
| $S\text{-}core_{\text{SC}}$ | s-core level | SC weights | – | [21,22] |
| $EC_{\text{SC}}$ | Eigenvector centrality | SC weights | – | [19,23,24] |
| $BC_{\text{SC}}$ | Betweenness centrality | SC lengths | – | [19,25–27] |
| $HC_{\text{SC}}$ | Harmonic centrality | SC lengths | – | [28,29] |
| $C_{\text{SC}}$ | Clustering coefficient | SC weights (log) | – | [19,21,30] |
| $PC_{SC \rightarrow SC}^{subj}$ | Participation coefficient | SC weights | SC, *subj* | [21,31,32] |
| $PC_{SC \rightarrow SC}^{grp}$ | Participation coefficient, group partition | SC weights | SC, *grp* | [31] |
| $z_{SC}^{subj}$ | Within-module degree z-score | SC weights | SC, *subj* | [31] |
| $z_{SC}^{grp}$ | Within-module degree z-score, group partition | SC weights | SC, *grp* | [31] |
| **Functional connectome (7 metrics)** | | | | |
| $Str_{\text{FC}}$ | Strength | FC weights | – | [19,20,33] |
| $S\text{-}core_{\text{FC}}$ | s-core level | FC weights | – | [22,34] |
| $EC_{\text{FC}}$ | Eigenvector centrality | FC weights | – | [19,23,35] |
| $HC_{\text{FC}}$ | Harmonic centrality | FC lengths | – | [28,36] |
| $C_{\text{FC}}$ | Clustering coefficient | FC weights | – | [19,30,37] |
| $PC_{FC \rightarrow FC}^{subj}$ | Participation coefficient | FC weights | FC, *subj* | [21,31,38] |
| $PC_{FC \rightarrow FC}^{grp}$ | Participation coefficient, group partition | FC weights | FC, *grp* | [21,31,38,39] |
| **Cross-modal (2 metrics)** | | | | |
| $PC_{FC \rightarrow SC}^{grp}$ | Cross-modal participation coefficient | FC weights | SC, *grp* | [31] |
| $PC_{SC \rightarrow FC}^{grp}$ | Cross-modal participation coefficient | SC weights | FC, *grp* | [31,40] |
| **Dynamic functional connectivity (1 metric)** | | | | |
| $PC_{dFC}^{SD}$ | Temporal variability (SD) of the participation coefficient | dFC frames | FC, *grp* | [41,42] |

**Notations, graph construction and modules.** Each connectome is an undirected weighted graph of $\mathrm{n}$ nodes (with $n$ = 162 VEP parcels), with $a_{ij}$ the connection between nodes $i$ and $j$ ($a_{ij} = 1$ if there is a connection, $0$ otherwise), and $w_{ij}$ its edge weight ($0 \leq w_{ij}$), and no self-connections ($w_{ii} = 0$). All metrics were computed with the Python implementation of the Brain Connectivity Toolbox (*bctpy*).[19]

***Structural connectome (SC).*** Edge weights are the SIFT2-weighted streamline counts between two parcels, symmetrised and multiplied by the SIFT2 proportionality coefficient $\mu$, so that they are expressed in units proportional to fibre density and are comparable across participants.[20] Strength, eigenvector centrality, *s*-core level, participation coefficients and within-module degree *z*-scores were computed on these weights. Path-based metrics require edge lengths that decrease with connection weight, and because streamline weights span several orders of magnitude, the reciprocal map $1/w_{ij}$ lets few strong edges dominate every shortest path. We therefore used a negative-log transform:[43]

$$L_{ij} = -\log\left(\frac{w_{ij}}{\max(W) + 1}\right)$$

under which the length of a path is the negative $\log$ of the product of its max-normalised weights, so that the strongest connections define the shortest paths and each additional step adds length. The strongest edge keeps a small positive length rather than zero, which the *bctpy* toolbox functions would read as an absent edge. For the clustering coefficient, which is weight- rather than path-based, the same dynamic range was handled by computing it on range-compressed weights $w'_{ij} = \log(1 + w_{ij}/\tilde{w})$, where $\tilde{w}$ is the median of the non-zero weights.

***Functional connectome (FC).*** Edge weights are the Pearson correlations between denoised parcel time series, estimated with Ledoit–Wolf shrinkage;[44] negative correlations were set to zero. Following Gordon et al.,[39] the graph was proportionally thresholded at densities from 7.5 % to 20 %, each nodal metric was computed at every density, and the metric was summarised as the area under the curve across densities. Edge lengths for path-based metrics were taken as the inverse of the thresholded weights. Dynamic FC (dFC) matrices were obtained with the spatial-distance estimator of Thompson et al.,[41] which weights each frame's co-fluctuation by the min–max-normalised inverse Euclidean distance to the other frames, and were computed on usable (non-censored) frames only.

***Module partitions.*** Module-based metrics (participation coefficient and within-module degree *z*-score) depend on a partition of the nodes into modules $m$. Three partitions were used: **(i)** a subject-specific partition ($subj$), obtained for each participant by consensus clustering[45] of modularity-maximising partitions (Leiden algorithm[46]) of the thresholded graphs; **(ii)** a fixed group-level partition ($grp$), derived by pooling the co-assignment matrices of all control participants and applied identically to every participant to allow cross-subject comparability; and **(iii)** cross-modal combinations, in which the edges of one modality are evaluated against the group partition of the other (FC edges with SC modules, FC→SC; SC edges with FC modules, SC→FC). Following Gordon et al.,[39] nodes whose strength fell in the lowest percentiles ($25^{th}$) of the network had their participation coefficient set to zero, since the participation coefficient of a weakly connected node is unstable and such a node is likely not a hub.

**Degree, strength, and *s*-core.** The *degree* $k_i$ of a node $i$ is the number of non-zero edges connected to it, and its *strength* is the total weight of these connections,

$$Str_i = s_i = \sum_{j \neq i} w_{ij}$$

In SC, strength measures how wired a parcel is (and increases with parcel size); in FC it measures how strongly a parcel is synchronised with the rest of the brain.[47]

***Eigenvector centrality*** weights each connection by the centrality of the neighbour it reaches; it is the $i$-th element of the principal eigenvector of the weight matrix, as proposed in *bctpy* toolbox:[19]

$$EC_i = \frac{1}{\lambda_{\text{max}}} \sum_{j} w_{ij} \cdot EC_j$$

where $\lambda_{\text{max}}$ is the largest eigenvalue of $W$. In SC, high *EC* value indicates a parcel wired to the highly wired parcels of the structural core;[24] in FC, a parcel synchronised with the core of mutually synchronised regions.[35]

***s-core level*** generalises the *k*-core decomposition to dense unthresholded weighted graphs.[22] The nodes are pruned iteratively at increasing strength $s$, and the *s*-core level of a node is the highest $s$ at which it is still retained. A high *s*-core level identifies membership of the densely interconnected core of the network: the structural streamlines core for SC,[21,48] and the core of mutually synchronised regions for FC.[33,34]

**Path-based measures (betweenness and harmonic centrality).** For the length $d_{\text{ij}}$ of the shortest path between $i$ and $j$ on the edge lengths defined above:

***Betweenness centrality*** is the fraction of all shortest paths that pass through node $i$,[26]

$$BC_i = \frac{2}{(n-1)(n-2)} \sum_{\substack{h,j \in N \\ h \neq i \neq j}} \frac{\sigma_{hj}(i)}{\sigma_{hj}}$$

where $\sigma_{hj}$ is the number of shortest paths between $h$ and $j$ and $\sigma_{hj}(i)$ the number of those passing through $i$. A high value marks a routing parcel on which many short structural paths depend,[27] or act as intermodular functional bridges.[49]

***Harmonic centrality*** is the mean inverse shortest-path length from a node to all others,[28]

$$HC_i = \frac{1}{n-1} \sum_{j \neq i} \frac{1}{d_{ij}}$$

with unreachable pairs contributing zero, and is a measure of nodal efficiency. A high value designates a parcel that is topologically close to every other parcel (reachable through few strong connections).[29,36]

**Clustering coefficient.** The clustering coefficient measures how strongly the neighbours of a node are connected to each other. For both SC and FC we used the fully weighted formulation of Zhang and Horvath,[30] which has no binary-degree denominator and is therefore not dominated by a single strong edge on dense weighted graphs,

$$C_i = \frac{\sum_{j,h} \widehat{w_{ij}} \widehat{w_{jh}} \widehat{w_{hi}}}{\sum_{j \neq h} \widehat{w_{ij}} \widehat{w_{ih}}} = \frac{\sum_{j,h} \widehat{w_{ij}} \widehat{w_{jh}} \widehat{w_{hi}}}{\left(\sum_j \widehat{w_{ij}}\right)^2 - \sum_j \widehat{w_{ij}^2}}$$

where $\hat{w} = w / \max(W)$ are the weights rescaled to $[0, 1]$, based on the thresholded correlations for FC and the log-compressed weights $w'$ for SC. The numerator is the total weight of the triangles closed through node $i$ and the denominator the total weight of the paths of length two centred on $i$, so $C_i$ ranges from 0 to 1 and is set to 0 for nodes with fewer than two neighbours. A high value indicates a parcel embedded in a segregated, densely inter-wired (SC)[21] or mutually synchronised (FC)[37] neighbourhood.

**Module-based measures (participation coefficient, within-module degree z-score).** Given a partition of the nodes into $M$ modules and $s_i(m)$ the total weights of connections between $i$ and all nodes in module $m$, the *participation coefficient* is:[31]

$$PC_i = 1 - \sum_{m \in M} \left(\frac{s_i(m)}{s_i}\right)^2$$

$PC_i$ is close to 0 when all connections of a node fall within a single module and approaches 1 when they are evenly distributed across modules. It identifies bridging (connector) parcels, whose structural wiring ($PC_{\mathrm{SC} \rightarrow \mathrm{SC}}$) or functional connectivity ($PC_{\mathrm{FC} \rightarrow \mathrm{FC}}$) spans many modules.

The cross-modal variant based on the distribution of functional connections across structural modules $PC_{\mathrm{FC} \rightarrow \mathrm{SC}}^{\mathrm{grp}}$ is high in parcels whose functional synchronisation spans several anatomically segregated structural modules (acting as functional bridges), while $PC_{\mathrm{SC} \rightarrow \mathrm{FC}}^{\mathrm{grp}}$ is high in parcels whose white-matter connections reach several functional systems (anatomical bridges between functional networks).

The ***within-module degree z-score***:[31]

$$z_i = \frac{k_{i,m(i)} - \langle k_{m(i)} \rangle}{\sigma_{k,m(i)}}$$

compares the connections of node $i$ inside its own module $m(i)$ with the mean $\langle k_{m(i)} \rangle$ and standard deviation $\sigma_{k,m(i)}$ of connections over the nodes of the module. A high value indicates a provincial hub, strongly wired within its own structural module. In FC correlation graphs this measure is equivalent to strength.[38]

**Temporal variability of the participation coefficient.** For each usable frame $t$ of the dFC time series, the participation coefficient $PC_i(t)$ was computed on the frame-wise connectivity matrix $W(t)$ against the fixed group-level FC partition, corresponding to a “static-community” participation coefficient, so that values are comparable across frames and participants.[50] The metric is the standard deviation (SD) of this quantity over the $T$ usable frames:

$$PC_{\mathrm{dFC},i}^{\mathrm{SD}} = SD_t[PC_i(t)]$$

averaged over the two runs with weights proportional to their number of usable frames. A high value marks a parcel that alternates over time between within-module and across-module synchronisation; a low value marks a temporally stable role. Because motion censoring breaks temporal adjacency, metrics that count switches between consecutive frames (flexibility, promiscuity)[42] were not used.

**Supplementary Fig. 2 | Graphical summary of the processing pipeline**. Segmentation, parcellation and post-implantation CT coregistration were performed on high-resolution MP2RAGE sequences to define parcels and their contribution to the epileptogenic network based on SEEG exploration. Connectomes were derived from DWI and rs-fMRI sequences and anatomical parcellation, and graph metrics were computed from both structural (SC) and functional (FC) connectomes. Finally, the anatomical parcellation was resliced in sodium space to extract the mean TSC and $f_{Na}$ of each region.

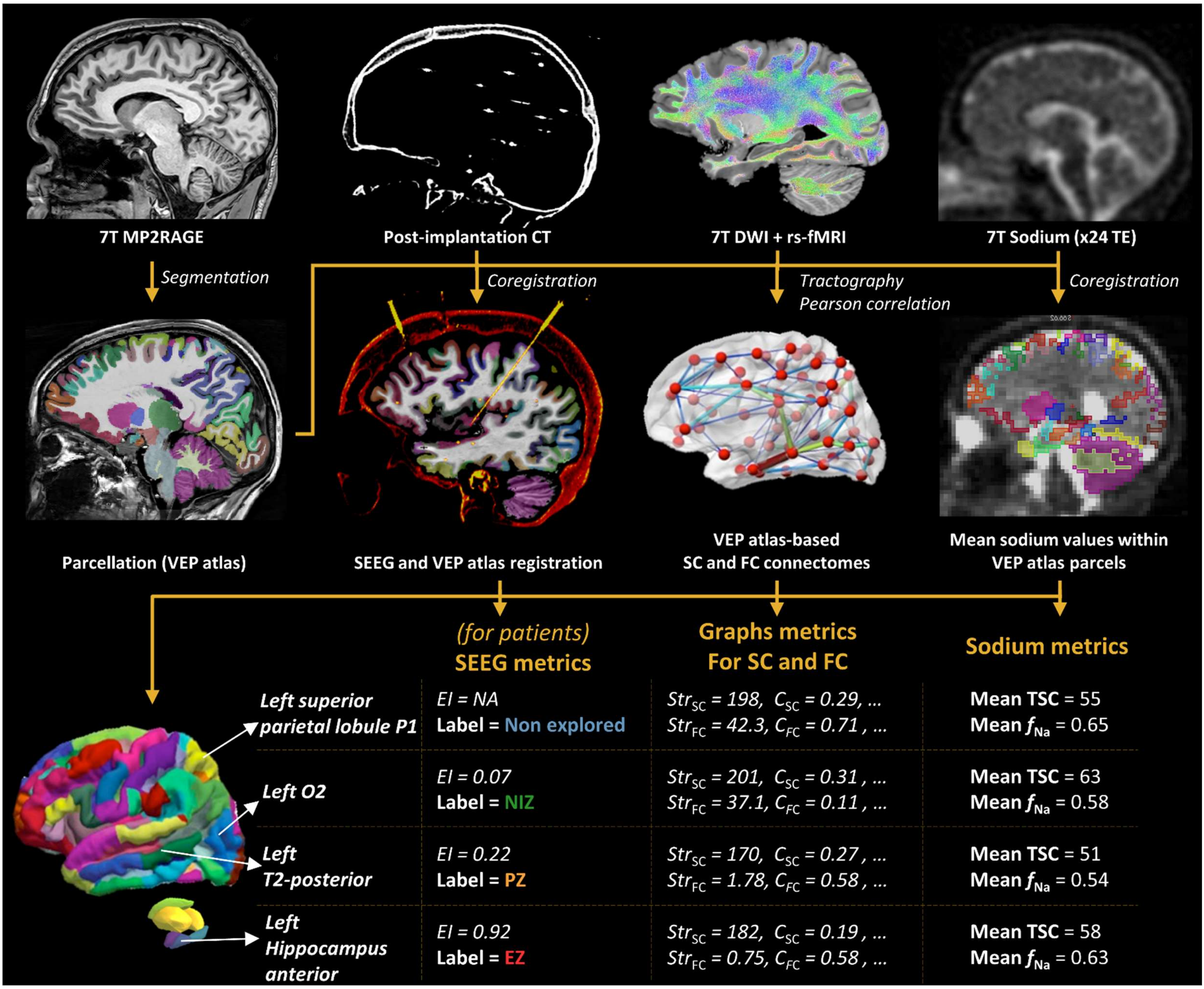

**Supplementary Fig. 3 | Dissociation and convergence of the hubness dimensions**. All panels use the control composite maps expressed as within-family *z*-scores after parcel-volume residualisation, as in Figure 1C. **(A)** Parcel-wise comparison of each pair of hubness dimensions. The dashed line is the identity, the colour of each parcel encodes the distance from that line (*i.e.*, the residual of one dimension vs. the other). *L/R = Left/Right. Insets show anatomical distribution of residuals on the left hemisphere for reference.* **(B)** Shared hubness between pairs of dimensions (*red/blue = hub/non-hub in both dimensions*). Left hemisphere shown. **(C)** Convergence of the three hubness dimensions. Colour encodes the mean *z*-score of each parcel across the three dimensions; opacity encodes their concordance (defined as $1 - SD/1.6$, 1.6 being the $99^{th}$ percentile of the across-dimension SD of *z*-score).

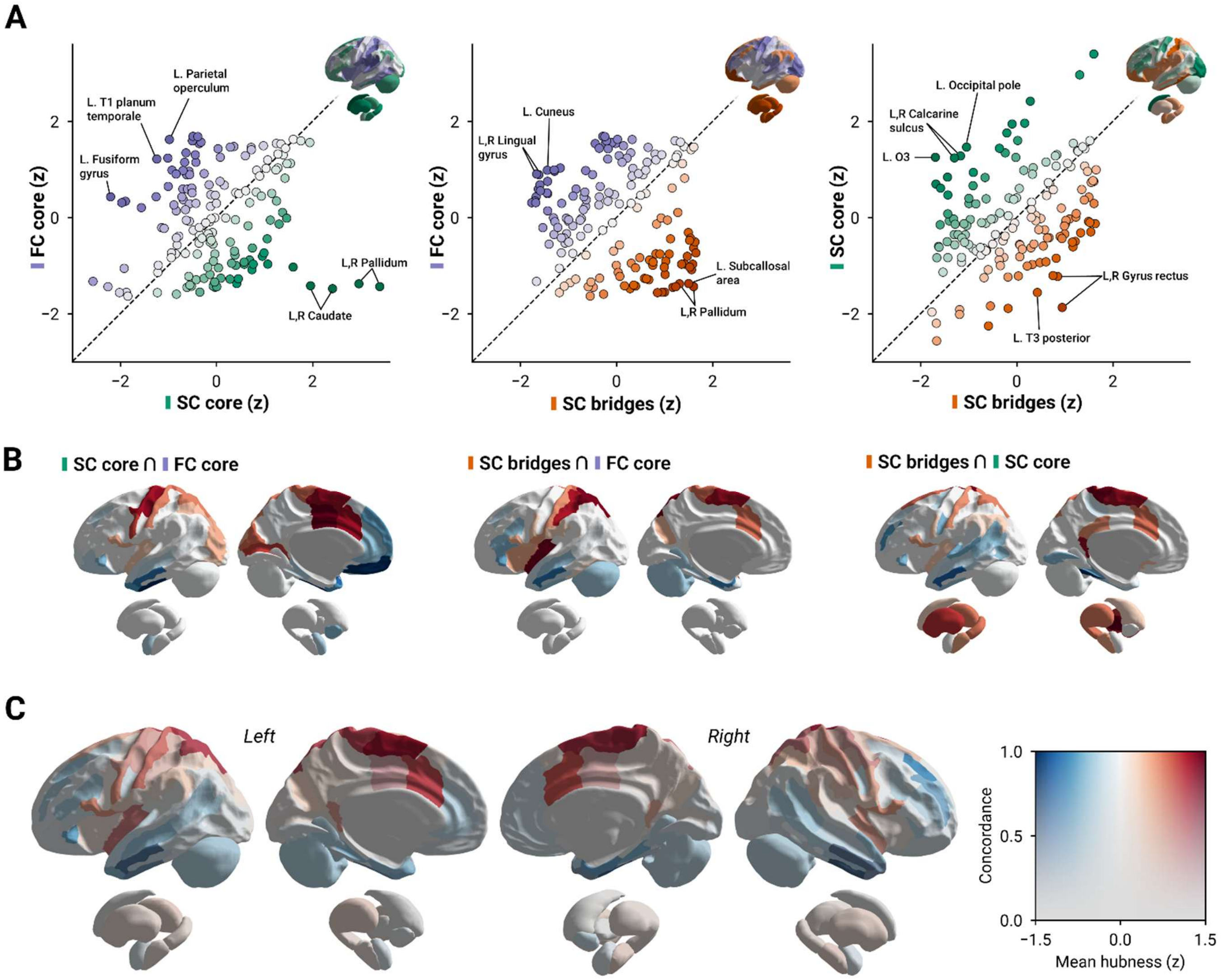

**Supplementary Fig. 4 | Hubness dimension structure with global signal regression (GSR). (A)** Metric–metric similarity and **(B)** clustering recomputed with GSR-based denoising: the same three-family partition re-emerges (F1 to F3), with an additional singleton F4 family for the FC-based clustering coefficient.

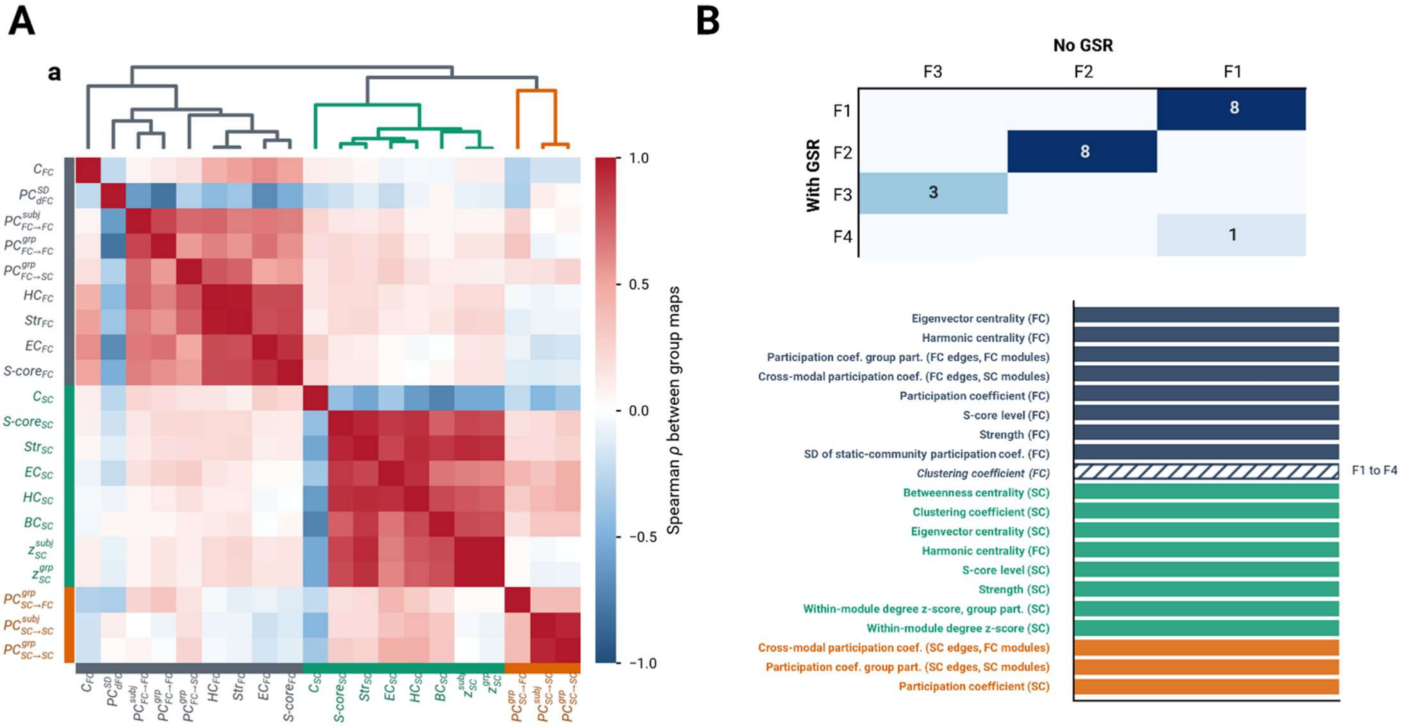

**Supplementary Table 2 | First-principal-component loadings defining the three hubness dimensions.** For each metric family identified in controls (notation follows Fig. 1), the loadings of the first principal component of the $z$-scored, sign-oriented group rank maps were fixed as the weights of the composite dimension used in all subsequent analyses, including in patients. Loadings in the arbitrary SVD scale are normalised so that absolute weights sum to 100 % within each dimension; negative loadings indicate metrics that track the dimension inversely. SC, tractography-based structural connectome; FC, resting-state functional connectome; dFC, dynamic functional connectivity.

| Notation | Metric | Loadings (%) |
| --- | --- | --- |
| **Functional connectivity core (9 metrics)** | | |
| $EC_{\mathrm{FC}}$ | Eigenvector centrality | +12.2 |
| $HC_{\mathrm{FC}}$ | Harmonic centrality | +12.1 |
| $Str_{\mathrm{FC}}$ | Strength | +11.9 |
| $S\text{-}core_{\mathrm{FC}}$ | s-core level | +11.9 |
| $PC_{FC \rightarrow FC}^{subj}$ | Participation coefficient | +11.6 |
| $PC_{FC \rightarrow FC}^{grp}$ | Participation coefficient, group partition | +10.8 |
| $PC_{dFC}^{SD}$ | Temporal variability (SD) of the participation coefficient | -10.8 |
| $PC_{FC \rightarrow SC}^{grp}$ | Cross-modal participation coefficient | +10.2 |
| $C_{\mathrm{FC}}$ | Clustering coefficient | +8.5 |
| **Structural connectivity core (8 metrics)** | | |
| $Str_{\mathrm{SC}}$ | Strength | +13.9 |
| $HC_{\mathrm{SC}}$ | Harmonic centrality | +13.3 |
| $S\text{-}core_{\mathrm{SC}}$ | s-core level | +13.1 |
| $z_{SC}^{subj}$ | Within-module degree z-score | +13.1 |
| $z_{SC}^{grp}$ | Within-module degree z-score, group partition | +12.8 |
| $BC_{\mathrm{SC}}$ | Betweenness centrality | +12.8 |
| $EC_{\mathrm{SC}}$ | Eigenvector centrality | +11.9 |
| $C_{\mathrm{SC}}$ | Clustering coefficient | -9.0 |
| **Structural connectivity bridges (3 metrics)** | | |
| $PC_{SC \rightarrow SC}^{grp}$ | Participation coefficient, group partition | +38.0 |
| $PC_{SC \rightarrow SC}^{subj}$ | Participation coefficient | +37.8 |
| $PC_{SC \rightarrow FC}^{grp}$ | Cross-modal participation coefficient | +24.2 |

### Supplementary Table 3 | Patient demographic and clinical characteristics

| Characteristic | Patients with DWI ∪ rs-FMRI ($n$ = 75) | Patients with SEEG data ($n$ = 39) |
| --- | --- | --- |
| Females, n (%) | 34 (45.3) | 18 (46.2) |
| Age at MRI, years, mean [range] | 32.3 [15–57] | 30.5 [15–56] |
| Age at epilepsy onset, years, mean [range] | 14.7 [0–43] | 15.4 [0–50] |
| Disease duration at MRI, years, mean [range] | 19.2 [5–47] | 18.2 [5–47] |
| EZ lateralisation, n (%) | | |
| Left | 26 (34.7) | 21 (53.8) |
| Right | 21 (28.0) | 14 (35.9) |
| Bilateral | 6 (8.0) | 3 (7.7) |
| Missing or undetermined | 22 (29.3) | 1 (2.6) |
| EZ localisation, n (%) | | |
| Temporal (including temporal plus) | 32 (42.7) | 23 (59.0) |
| Extratemporal | 21 (28.0) | 15 (38.5) |
| *Prefrontal* | *8 (10.7)* | *7 (17.9)* |
| *Posterior* | *5 (6.7)* | *2 (5.1)* |
| *Insulo-opercular* | *5 (6.7)* | *4 (10.3)* |
| *Central-premotor* | *3 (4.0)* | *2 (5.1)* |
| Missing or undetermined | 22 (29.3) | 1 (2.6) |
| MRI-negative, n (%) | 30 (40.0) | 22 (56.4) |
| MRI-visible lesion, n (%) | 24 (32.0) | 16 (41.0) |
| FCD type 2 | 11 (14.7) | 6 (15.4) |
| FCD type 1 | 1 (1.3) | 1 (2.6) |
| DNET | 3 (4.0) | 2 (5.1) |
| Gliosis | 3 (4.0) | 2 (5.1) |
| Heterotopia | 3 (4.0) | 3 (7.7) |
| Ganglioglioma | 1 (1.3) | 1 (2.6) |
| Hypothalamic hamartoma | 1 (1.3) | 1 (2.6) |
| Hippocampal sclerosis | 1 (1.3) | 0 (0.0) |
| SEEG performed, n (%) | 35 (46.7) | 39 (100.0) |
| Surgery performed, n (%) | 34 (45.3) | 21 (53.8) |
| Histological diagnosis, n (% of operated) | | |
| Unknown | 12 (35.3) | 3 (14.3) |
| FCD type 1 | 4 (11.8) | 4 (19.0) |
| FCD type 2 | 9 (26.5) | 5 (23.8) |
| FCD type 3 | 1 (2.9) | 1 (4.8) |
| Mild gliosis | 3 (8.8) | 3 (14.3) |
| DNET | 2 (5.9) | 1 (4.8) |
| Hippocampal sclerosis | 1 (2.9) | 1 (4.8) |
| Ganglioglioma | 1 (2.9) | 1 (4.8) |
| Oligodendroglioma | 0 (0.0) | 0 (0.0) |
| Heterotopia | 0 (0.0) | 1 (4.8) |
| Hypothalamic hamartoma | 1 (2.9) | 1 (4.8) |
| Cavernoma | 0 (0.0) | 0 (0.0) |
| Surgical outcome, n (% of operated) | | |
| Engel I | 18 (52.9) | 12 (57.1) |
| Engel II | 7 (20.6) | 5 (23.8) |
| Engel III | 6 (17.6) | 2 (9.5) |
| Engel IV | 3 (8.8) | 2 (9.5) |

Values are n (%) unless stated otherwise. The DWI ∪ rs-FMRI column describes the union of patients entering the structural (n = 43) and functional (n = 54) hubness analyses; 22 patients contribute to both. The SEEG column describes the patients whose EI data was available.

Abbreviations: EZ = epileptogenic zone; DNET = dysembryoplastic neuroepithelial tumour; FCD = focal cortical dysplasia; SEEG = stereo-electroencephalography.

**Supplementary Fig. 5 | Sodium signal changes with epilepsy: global and regional differences for TSC and $f_{Na}$. (A)** Mean TSC and $f_{Na}$ in the control group; sodium values are corrected for age, sex and scanner. **(B)** Group-level sodium changes in patients, expressed as robust median z-scores of each parcel’s corrected sodium value compared with homologous parcels in controls; outlined regions show $P < .05$ (corrected for multiple comparisons across 162 VEP parcels), with confidence encoded by transparency.[51,52] **(C)** Whole-brain TSC and $f_{Na}$ differences between patients and controls; one dot per participant, estimates show median and bootstrap 95 % CI. **(D–E)** TSC and $f_{Na}$ differences within EZ, PZ and NIZ in patients compared with homologous regions in controls.

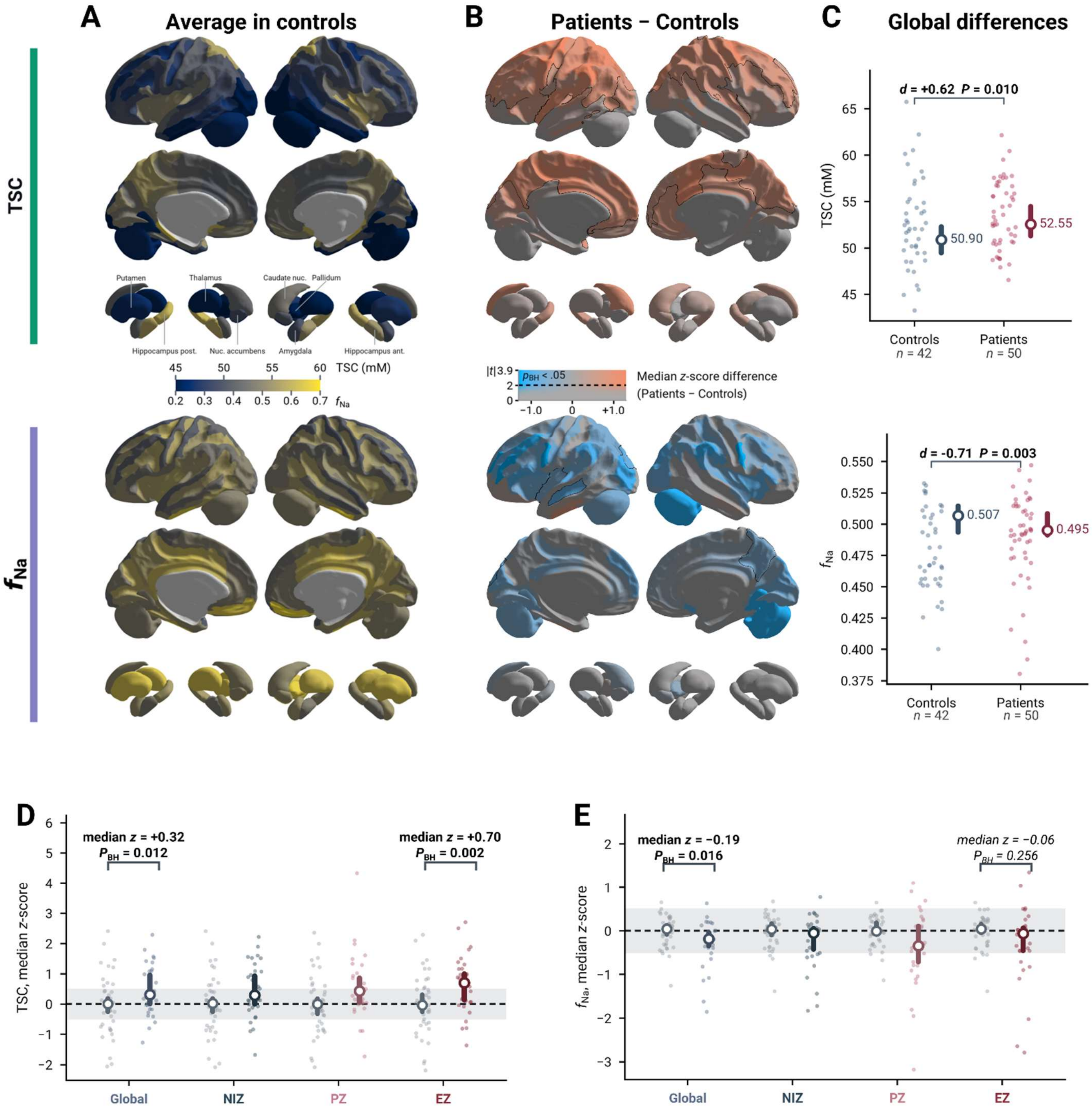
